# Particles, Temperature and Microbes: Drivers of Enterovirus Stability in Estuarine Waters

**DOI:** 10.64898/2026.12.29.26371659

**Authors:** Aina Astorch-Cardona, Stijn H. Peeters, Laurine Mancardi, Htet Kyi Wynn, Marion Desdouits, Tamar Kohn

## Abstract

Viral contamination of shellfish-growing waters represents a significant public health concern, as bivalve shellfish can accumulate infectious viruses from surrounding waters. In this study, we investigated how contrasting environmental conditions influence the partitioning and persistence of two enterovirus (EV) types - Echovirus 11 (E11) and Coxsackievirus B5 (CVB5) - in water from the Loire estuary. Partitioning and decay experiments were performed using water samples collected across three seasons, in the presence and absence of the indigenous microbial community. E11 and CVB5 differed substantially in their partitioning between the solid and liquid fractions of estuarine water, with 0.8 of E11 but only 0.2 of CVB5 recovered in the particle-associated fraction. Particle association also had virus-specific effects on persistence: CVB5 was consistently more stable in the solid than in the liquid fraction, whereas the effect on E11 decay varied across water samples and incubation temperatures. Temperature was an important modulator of viral decay, while the relative contributions of abiotic and microbial processes varied with EV type and water fraction. A quantitative model identified temperature, EV type and their interaction with water fraction as drivers of decay. These findings highlight the importance of virus-specific partitioning and persistence for understanding the fate of enteric viruses in estuarine waters, which is relevant to environmental surveillance and the assessment of potential public health risks associated with waterborne viral contamination, particularly in shellfish-growing areas.

**HIGHLIGHTS:**

- Partitioning differs between EV types: CVB5 exhibits a lower particle-associated fraction than E11 in estuarine water.
- Particle-associated CVB5 is more stable than particle-associated E11.
- E11 and CVB5 decay at similar rates when freely suspended.
- Both abiotic and microbial processes contribute to E11 decay, whereas CVB5 decay is mainly microbial.
- EV decay in Loire estuarine water can be predicted based on temperature, EV type and the interaction between EV type and water fraction.

## 1. INTRODUCTION

Bivalve shellfish continuously filter large volumes of water and can thereby accumulate contaminants present in their surrounding environment, including human waterborne pathogens (Burkhardt and Calci, 2000). This bioaccumulation process makes shellfish an important vehicle for the transmission of pathogenic microorganisms. Among viral pathogens, norovirus is the leading cause of acute gastroenteritis worldwide (Liao et al., 2021; Lucero et al., 2021; Prasad et al., 2025) and is implicated in more than 80% of shellfish-borne outbreaks (Bellou et al., 2013). However, shellfish can also harbor a wide range of other enteric viruses, including enteroviruses (EVs), which have been repeatedly detected in oysters and other bivalve mollusks (Desdouits et al., 2023; Le Guyader et al., 2000, 2008).

EVs are non-enveloped RNA viruses that can be transmitted via the fecal-oral route (Fong and Lipp, 2005). They are associated with a wide range of clinical manifestations, ranging from mild gastrointestinal symptoms to neurological and cardiac complications (Morvan et al., 2025). EVs are shed in large quantities in the feces of infected individuals (Gerba, 2000) and can therefore be released into aquatic environments through discharges of untreated or partially treated sewage. Once introduced into surface waters, EVs can be transported downstream and eventually reach estuarine and coastal environments (Ferguson et al., 2003; Le Guyader et al., 2014). This is particularly relevant in areas that support shellfish production such as estuaries, where water quality directly affects seafood safety (Le Guyader et al., 2000, 2009). In estuaries, water contamination by human enteric viruses presents a concern not only for public health, but also for the economic sustainability of the shellfish industry and the coastal communities that depend on it (Bellou et al., 2013).

EVs can remain infectious in aquatic environments for extended periods of time, increasing their potential to contaminate shellfish-growing waters (Gerba, 2005). Previous studies have shown that EVs can persist from days to several months in natural waters (Lo et al., 1976; Prevost et al., 2016; Yates et al., 1985), although their stability can vary depending on EV type (Corre et al., 2022; Herrmann et al., 1974; Ward et al., 1986) and on local conditions. Both abiotic and biotic factors have been reported to influence EV stability (Boehm et al., 2019; Olive et al., 2020; Yan et al., 2024), including temperature, salinity, sunlight exposure, indigenous microbial communities and interactions with suspended particles. In estuaries, association with particles has been reported to enhance viral stability, resulting in different dynamics for particle-associated and freely suspended viruses (Smith et al., 1978). Because particle-associated viruses are more likely to be retained by filter-feeding shellfish (Landry et al., 1983; Richards, 2016), association with particles may influence both viral stability and the likelihood of shellfish contamination.

In this work, we focus on the effect of contrasting environmental conditions on virus stability in estuarine water. To this end, we investigated the decay of two EV types, Echovirus 11 (E11) and Coxsackievirus B5 (CVB5), in waters from the Loire estuary. The Loire estuary provides a valuable system in which to investigate the effect of fluctuating environmental conditions. As a macrotidal estuary, it is characterized by an estuarine turbidity maximum (ETM), an area of elevated suspended sediment concentrations that forms in the transition zone between freshwater and seawater (Burchard et al., 2018). The position and extent of the ETM vary seasonally with river discharge and are also influenced by tidal conditions (Jalón-Rojas et al., 2016). As a result, environmental conditions at the mouth of the estuary can vary considerably throughout the year. At the Villes-Martin beach sampling site (Figure 1), salinity may range from near-freshwater conditions during periods of high river discharge (∼1.5 parts per thousand (ppt)) to marine conditions during low-flow periods (with maximal values of 33 ppt), while turbidity can vary between 9 and 5530 Nephelometric Turbidity Unit (NTU) due to ETM dynamics (GIP Loire Estuaire, n.d.; Grasso Florent and Caillaud Matthieu, 2023). Water temperature also varies seasonally with maximum temperatures of around 20°C in the summer and minimum temperatures of 8°C in the winter (GIP Loire Estuaire, n.d.). This natural variability reflects seasonal variations and provides an opportunity to investigate EV stability under contrasting estuarine conditions, including those that may occur during periods of elevated suspended particle concentrations or increased salinity.

**Figure 1.**
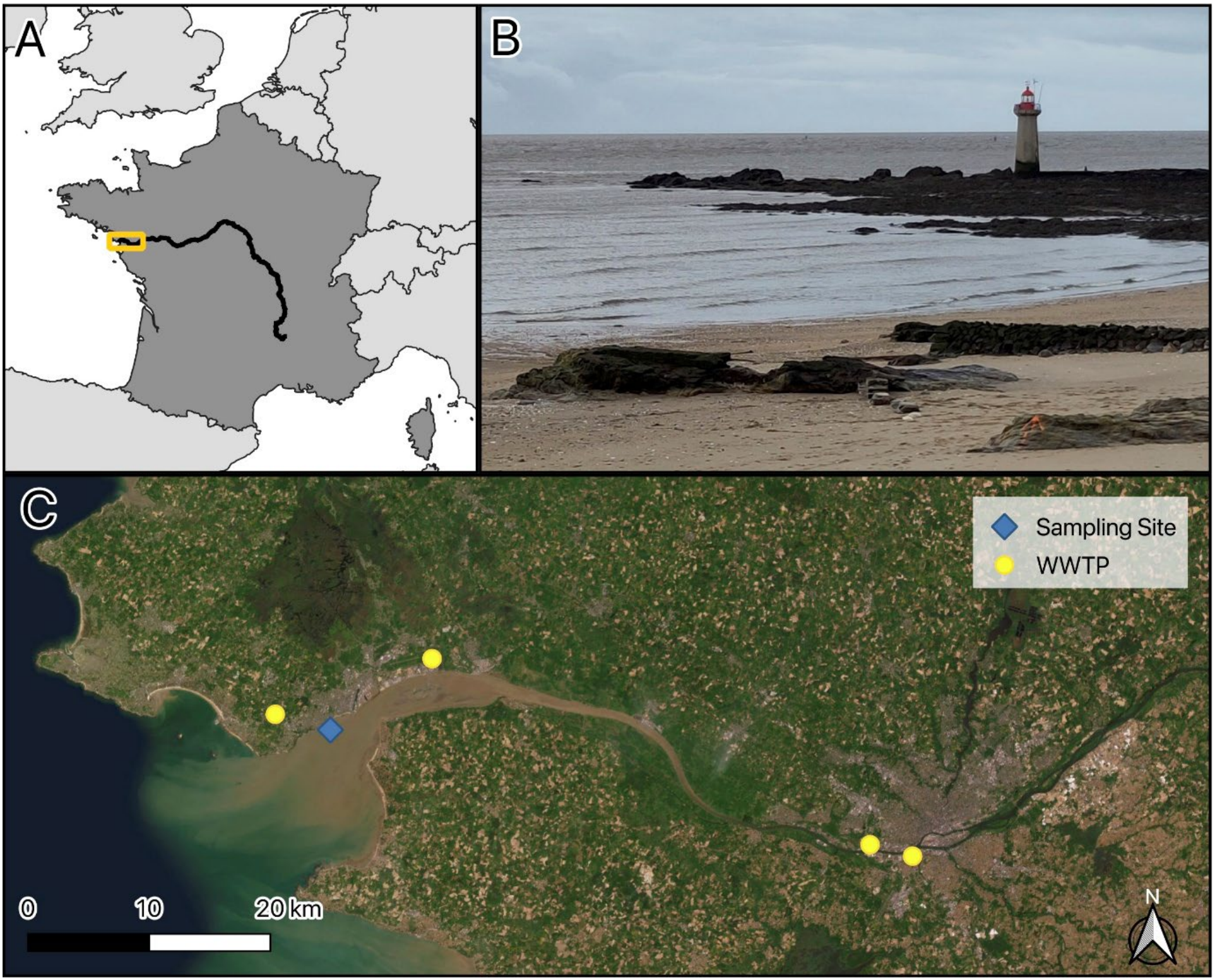
Location of the sampling site in the Loire estuary in western France. (A) Map showing the course of the Loire River and the location of its estuary (yellow square). (B) Photograph of the estuarine water sampling site at Villes-Martin (photograph by Marion Desdouits). (C) Close-up of the estuary showing the estuarine water sampling site (blue diamond) and the main wastewater treatment plants (WWTPs; yellow circles). Maps were created using QGIS. Satellite imagery source: ESRI World Imagery basemap (sources: Esri, DigitalGlobe, GeoEye, i-cubed, USDA FSA, USGS, AEX, Getmapping, Aerogrid, IGN, IGP, swisstopo, and the GIS User Community). Map lines delineate study areas and do not necessarily depict accepted national boundaries.

Here we incubated CVB5 and E11 in water collected from the Loire estuary across different seasons. Batch microcosm experiments were performed by spiking estuarine water samples with either virus and measuring the decay kinetics of particle-associated and freely suspended viruses over a range of abiotic (different temperatures, suspended particle concentrations and salinities) and biotic (microbial community presence) conditions. The resulting data were used to develop a quantitative model of EV decay in the Loire estuary, which returns the contribution of each driver and of the interactions between them. Finally, our results were interpreted in the context of the effects of contrasting environmental conditions in shellfish contamination.

## 2. METHODS

### 2.1. Viral stocks

Two EV types were used in this study: Echovirus 11 (E11) and Coxsackievirus B5 (CVB5). The E11 Gregory laboratory strain (GenBank accession no. X80059) was obtained from the American Type Culture Collection (ATCC VR737, VA, USA). The CVB5 strain (GenBank accession no. MG845891) was previously isolated from wastewater collected in Lausanne, Switzerland, as described elsewhere (Meister et al., 2018).

Viral stocks of each EV type were prepared as previously described (Astorch-Cardona et al., 2026) and their infectious concentrations were determined using a most probable number (MPN) infectivity assay. Detailed procedures can be found in the Supplementary Methods section of the Supplementary Material.

### 2.2. Site description and sampling strategy

The Loire River is the largest river in France, and its basin drains approximately 20% of the country’s territory. Its estuary, located on the Atlantic coast, is a macrotidal and highly turbid system. Estuarine water was collected at Villes Martin beach (Figure 1), located near the mouth of the Loire estuary in Saint-Nazaire. This site was selected because it is easily accessible, continuously monitored through *in situ* environmental probes and supports naturally occurring oyster populations, in which viral contamination has already been observed (Desdouits et al., 2021). In addition, the beach is used for recreational swimming during the summer and the site is located in an area potentially influenced by wastewater discharges, making it relevant for investigating the environmental stability of human enteric viruses.

To capture the variability of environmental conditions in the Loire estuary, water samples were collected in different seasons (29 April 2025, 25 August 2025 and 26 January 2026) and during different tides (low, medium and high, respectively). Estuarine water samples were collected approximately 2 m from the shoreline using clean 5 L polyethylene containers, and were then transported to the laboratory at 4°C. Upon arrival, samples were homogenized, aseptically aliquoted into 1 L polyethylene bottles and stored at 4°C until further processing. All physicochemical analyses and microcosm experiments were initiated within 48 h of collection.

### 2.3. Environmental characterization

The physicochemical characteristics of each water sample were determined from one of the 1 L aliquots, which was equilibrated to room temperature prior to analysis. Conductivity was measured using a 712 conductometer (Metrohm, Herisau, Switzerland), while pH was measured using an Orion VersaStar Pro pH meter (Thermo Fisher Scientific, MA, USA). Turbidity was measured using a portable turbidimeter (Aqualytic - Chemia Brugg AG, Brugg, Switzerland) and salinity was measured using a seawater refractometer (Red Sea Fish, Verneuil sur Avre, France). Total suspended solids (TSS) were quantified gravimetrically as described in detail in the Supplementary Methods section of the Supplementary Material.

### 2.4. Virus decay experiments

Batch microcosm experiments were conducted to evaluate the environmental stability of E11 and CVB5 in all three samples from the Loire estuary. Microcosms consisted of 30 ml of raw or autoclaved (121°C for 15 minutes) estuarine water inoculated with either E11 or CVB5 to an initial infectious titer of approximately 10^6^ MPN/ml. E11 and CVB5 were tested separately in independent microcosms. Following inoculation, microcosms were incubated in the dark under continuous rotation at 30 rpm (Reax 2 - Heidolph, Schwabach, Germany) at 4°C for 3 hours to allow virus partitioning between the liquid and solid fractions of the water while minimizing infectivity losses.

After the partitioning period, microcosms were transferred to refrigerators set at 8 or 15°C, or maintained at room temperature (22°C), and were incubated in the dark under continuous rotation at 30 rpm (Compact LabRoller II - Labnet, NJ, USA or Reax 2 - Heidolph, Schwabach, Germany). These three incubation temperatures were chosen since they fall within the range of temperatures measured in the Loire, and reflect winter, fall-spring and summer conditions, respectively. Aliquots (1 ml) were collected immediately after inoculation (t_0_), after the 3-hour partitioning period (t_3_), and after 24, 48, 72 and 96 hours of inoculation (t_24_, t_48_, t_72_ and t_96_). Because association with particles influences both virus stability and uptake by oysters and other shellfish, particle-associated and freely suspended viruses were enumerated separately. Specifically, the 1 ml aliquots were centrifuged at 21000 *g* for 15 minutes at 4°C and the supernatant was collected as the liquid fraction containing the freely suspended viruses, while the pellet was retained as the solid fraction containing the particle-associated viruses. Both fractions were stored at -20°C until infectious virus enumeration. Each experiment was performed in duplicate, except for autoclaved controls.

To investigate the decay of freely suspended viruses without confounding effects of solids, an additional set of microcosms was included in the experiments performed with the water samples from August and January, in which the particles were removed prior to virus inoculation (solids-removed microcosms). For this, 30 ml of each estuarine water sample were centrifuged (21000 *g* for 15 minutes at 4°C) and the supernatant, free of suspended solids, was subsequently inoculated with either E11 or CVB5. These microcosms were then incubated and sampled following the same protocol as described above but storing the 1 ml aliquots collected at the different timepoints directly at -20°C.

Prior to virus enumeration, particle-associated viruses in the solid fraction were eluted by resuspending pellets in 150 μl of autoclaved PBS amended with 150 μl of 0.22 μm filter-sterilized 2x beef extract (6%; Bacto^TM^ - Thermo Fisher Scientific, MA, USA) and 0.1 M glycine (Sigma-Aldrich, MA, USA) solution (pH 8), followed by incubation under rotation at 40 rpm (Compact LabRoller II - Labnet, NJ, USA) for 1 hour. Samples were then centrifuged at 21000 *g* for 15 minutes at 4°C, and the resulting supernatant was used for infectivity assays.

The virus titer measured at t_0_ corresponded well to the targeted titer spiked into the experiments, both in the standard (measured in the solid fraction eluate and the liquid fraction) and in the solids-removed (measured in the liquid fraction) microcosms, confirming that the elution method was efficient (Supplementary Figure S1).

The fraction of infectious particle-associated viruses after the 3-hour partitioning period was calculated by comparing the number of infectious viruses eluted from the solid fraction at the end of the partitioning period (t_3_) with the total number of infectious viruses measured at the same timepoint (t_3_):

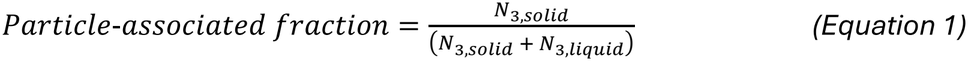

where *N_3,solid_* is the number of infectious viruses in 0.3 ml of eluent at t_3_ and *N_3,liquid_* is the number of infectious viruses at t_3_ in the 1 ml liquid fraction.

Virus decay rate constants (*k*, h^-1^) were determined separately for particle-associated and freely suspended viruses in the solid and liquid fractions, respectively. Values of *k* were obtained by least square fit of decay data versus time, pooled across duplicate experiments, to a first-order decay model:

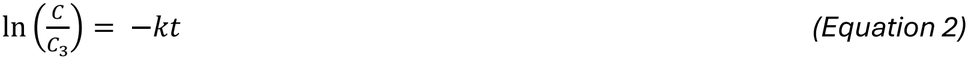

where *C* is the infectious virus titer at time *t* (h) in either fraction and *C_3_* is the infectious virus titer measured at t_3_ in either fraction. Each *k* was retained together with the standard error (SE) of the fitted slope.

The contributions of microbial and abiotic processes to virus decay were estimated by comparing *k*s measured in raw and autoclaved estuarine water, both in the liquid and solid fractions. Specifically, we assumed:

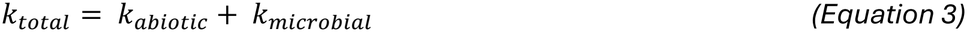

where *k_total_* is the first-order *k* determined in the solid or liquid fraction of raw estuarine water, *k_abiotic_* is the *k* in the corresponding fraction of autoclaved estuarine water, and *k_microbial_* is the difference between the two.

### 2.5. Modelling

A model was developed to relate biophysical parameters to the corresponding *k*s. As a first step, condition-specific *k*s, which were estimated by fitting a first-order decay model to the experimental data (section 2.4), were evaluated against a Weibull survival model by Akaike Information Criterion. First-order won out in 32 of the 36 conditions and was therefore used throughout (Chick, 1908; Peleg and Cole, 1998). The resulting 36 *k*s (two EV types, two water fractions, three temperatures and three estuarine water samples) were then used to build a quantitative model relating each *k* to incubation temperature, EV type and water fraction, with TSS employed only in a sensitivity model that omits the water-sample groupings (Tables 1 and 2).

**Table 1.** Physicochemical parameters of the three estuarine water samples used for microcosm experiments.

| **Sample** | **Collection date** | **Collection tide** | **TSS (mg/l)** | **Salinity (ppt)** | **Turbidity (NTU)** | **Conductivity (mS/cm)** | **pH** |
|---|---|---|---|---|---|---|---|
| April | 29.04.2025 | Low | 88 | 19.3 | 82.9 | 28.19 | 8.05 |
| August | 25.08.2025 | Medium | 194.2 | 26 | 128 | 38.31 | 7.88 |
| January | 26.01.2026 | High | 72.1 | 12.6 | 61.6 | 17.85 | 7.95 |

**Table 2.** ks for each EV type at each condition. k solid and k liquid were calculated as described in Equation 2, k solid abiotic, k solid microbial, k liquid abiotic and k liquid microbial were calculated as shown by Equation 3. A visual representation of this table can be found in the Supplementary Material as Supplementary Figure S5.

| **Organism** | **Temperature** | **TSS** | **Salinity** | **k solid** | **k solid abiotic** | **k solid microbial** | **k liquid** | **k liquid abiotic** | **k liquid microbial** |
|---|---|---|---|---|---|---|---|---|---|
| E11 | 8 | 88 | 19.3 | 0.020 | 0.031 | -0.011 | 0.016 | 0.021 | -0.005 |
| E11 | 8 | 194 | 26 | 0.029 | 0.020 | 0.009 | 0.035 | 0.003 | 0.032 |
| E11 | 8 | 72 | 12.6 | 0.029 | 0.024 | 0.005 | 0.008 | -0.007 | 0.016 |
| E11 | 15 | 88 | 19.3 | 0.060 | 0.005 | 0.055 | 0.050 | -0.004 | 0.054 |
| E11 | 15 | 194 | 26 | 0.054 | -0.025 | 0.079 | 0.037 | 0.022 | 0.014 |
| E11 | 15 | 72 | 12.6 | 0.048 | 0.002 | 0.046 | 0.016 | -0.003 | 0.019 |
| E11 | 22 | 88 | 19.3 | 0.077 | 0.044 | 0.033 | 0.060 | 0.015 | 0.045 |
| E11 | 22 | 194 | 26 | 0.045 | 0.036 | 0.009 | 0.048 | 0.035 | 0.013 |
| E11 | 22 | 72 | 12.6 | 0.066 | 0.015 | 0.052 | 0.030 | 0.006 | 0.025 |
| CVB5 | 8 | 88 | 19.3 | -0.013 | 0.004 | -0.017 | 0.021 | -0.016 | 0.037 |
| CVB5 | 8 | 194 | 26 | 0.004 | 0.003 | 0.001 | 0.020 | 0.002 | 0.018 |
| CVB5 | 8 | 72 | 12.6 | -0.001 | -0.018 | 0.017 | -0.005 | 0.015 | -0.020 |
| CVB5 | 15 | 88 | 19.3 | 0.003 | 0.013 | -0.010 | 0.030 | 0.010 | 0.020 |
| CVB5 | 15 | 194 | 26 | 0.003 | 0.004 | -0.001 | 0.042 | -0.004 | 0.046 |
| CVB5 | 15 | 72 | 12.6 | 0.027 | 0.002 | 0.025 | 0.023 | 0.002 | 0.021 |
| CVB5 | 22 | 88 | 19.3 | 0.018 | 0.005 | 0.013 | 0.045 | 0.000 | 0.045 |
| CVB5 | 22 | 194 | 26 | 0.017 | 0.008 | 0.009 | 0.062 | -0.001 | 0.064 |
| CVB5 | 22 | 72 | 12.6 | 0.034 | 0.028 | 0.006 | 0.041 | 0.005 | 0.035 |

Because each *k* is in itself an estimate carrying with it the sampling uncertainty (the SE of the regression slope) the *k* model was fitted by random effects meta-regression (DerSimonian and Laird, 1986). This approach ensures we can carry the sampling variance into the second stage inference, meaning precise *k*s carry more weight than uncertain *k*s.

Before any fitting, we established which of the measured water properties could be separated in this model design. Temperature, EV type and water fraction vary within each estuarine water sample and are therefore estimated from within-sample contrasts. TSS and salinity each only take one value per sample and co-vary, making them between-sample properties. This means that their effects on *k* are (statistically) neither separable from each other, nor from any batch or seasonal differences between the three estuarine samples.

The second stage model had three levels of variance, one for each source of uncertainty in the design. *k*s were modelled as:

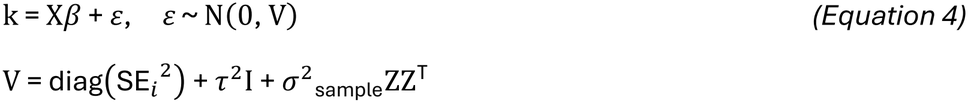

where k is the vector of the 36 measured rate constants, X the design matrix and *β* its coefficients. SE^2^ is the known variance of *k_i_* (see above), which differs per condition and enters V on the diagonal. *τ*^2^ is the residual between-condition heterogeneity that remains after the predictors and measurement error are accounted for, taken to be independent across conditions and enters V through *τ*^2^ times the identity matrix I. *σ*^2^_sample_ is the between-sample variance carried by waters collected on different dates which is what carries batch and/or seasonal patterns that can shift each measured *k* originating from the same sample in tandem, and this enters V through *σ*^2^_sample_ times ZZ^T^, where Z assigns each *k* to its estuarine sample, so that ZZ^T^ has entry one where two *k*s came from the same water and zero otherwise. This approach is identical to the rma / rma.mv model of the metafor package (Viechtbauer, 2010), fitted by generalized least squares for the fixed effects *β* and restricted maximum likelihood for the variance components.

We tested two versions of this model, differing in the between-sample terms. Model A (the unblocked model) allows TSS to enter the candidate set as the between sample variance component (*σ*^2^_sample_) is dropped. However, as we drop the between sample term, any difference between the three collections is attributed to whichever between-sample predictor is in the model (which is TSS). Model B is a blocked model which carries *σ*^2^_sample_, so every effect is estimated from contrasts made within an estuarine water sample. Because TSS and salinity are constant within a sample, they cannot be estimated under it at all. We used model B (blocked) throughout, unless stated otherwise.

Candidate model structures were compared using a small sample size information criterion and averaged. The candidate set was fixed before fitting constrained by marginality (each interaction requires its component effects to be present) and by three biophysical constraints: temperature is always present, TSS enters only in the context of the water fraction and at most three interactions are permitted. This yielded a total of 64 legal model structures for the unblocked model (model A) and 14 for the blocked model (model B). Structures were ranked by the Akaike’s information criterion for small samples (AICc) (Burnham and Anderson, 2004). Coefficients were then averaged across the confidence set defined as each score within ΔAICc ≤ 4 of the lowest scoring model structure.

Because the experimental design had three estuarine water samples, every effect was scored against a normal reference and a strict t-distribution with 2 degrees of freedom. We additionally measured the SE empirically by a pairs cluster bootstrap that resamples the three water samples with replacement (4000 resamples, whereby the spread is the empirically determined SE) (Cameron and Miller, 2015). The references, contrast covariance and bootstrap are described in the Supplementary Methods section of the Supplementary Material.

The selected structure was validated by predicting *k*s withheld from the fit, under both temperature and estuarine water sample holdout. The procedure and its results are shown in the Supplementary Methods section of the Supplementary Material. Within the experimental range (8-22°C) we took the temperature response to be linear, as an Arrhenius form fitted worse by AICc and extrapolated worse to held-out temperatures.

Finally, the fitted *k*s were used to project how long infectious EVs can persist in the solid and liquid fractions:

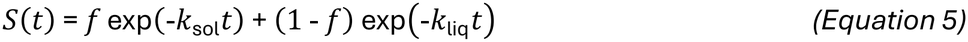

Where k_sol_ and k_liq_ are the fraction-specific *k*s as derived from the meta-regression and *f* the measured particle-associated fraction (as calculated in Equation 1). We assume no exchange of viral particles between the solid and liquid fraction after the 3-hour partitioning period.

Virus stability is summarized by the residual infectious fraction after 96 hours of incubation, as well as the time to a 1-log_10_ (90%) reduction (t_90_) - if reached - with uncertainty from a shared-draw (so k_sol_ and k_liq_ remain correlated) Monte Carlo over the decay-parameter covariance and the measured *f*. We report the point estimate and the 5-95% of 20k Monte Carlo draws.

## 3. RESULTS

Three estuarine water samples collected in spring (April), summer (August) and winter (January) were used to investigate EV stability under contrasting environmental conditions. The physicochemical parameters of the samples (Table 1) varied in terms of solid particle concentrations (i.e. TSS) and salinity, with TSS ranging from 72 to 194 mg/l and salinity from 12 to 26 ppt. Turbidity and conductivity closely mirrored TSS and salinity, respectively, while pH remained relatively constant across sampling periods. Both TSS and salinity were lowest in winter, highest in summer and intermediate in spring, resulting in a positive correlation between the two parameters. Although the samples did not encompass the full range of environmental variability reported for the Loire estuary (between 9 and 5530 NTU for turbidity and between 1 and 33 ppt for salinity), they captured a representative seasonal gradient and contrasting environmental conditions.

### 3.1. Association with particles differs between EV types

We first assessed virus partitioning between the solid and liquid fractions of estuarine water. Following a 3-hour incubation in estuarine water at 4°C, the particle-associated fraction in the three water samples ranged from 0.73 to 0.97 for E11 (mean: 0.8) and from 0.02 to 0.33 for CVB5 (mean: 0.2) (Figure 2). Despite the slight variability between samples, E11 consistently showed a higher particle-associated fraction than CVB5, indicating that the difference in partitioning between the two EV types was overall consistent across the samples investigated.

**Figure 2.**
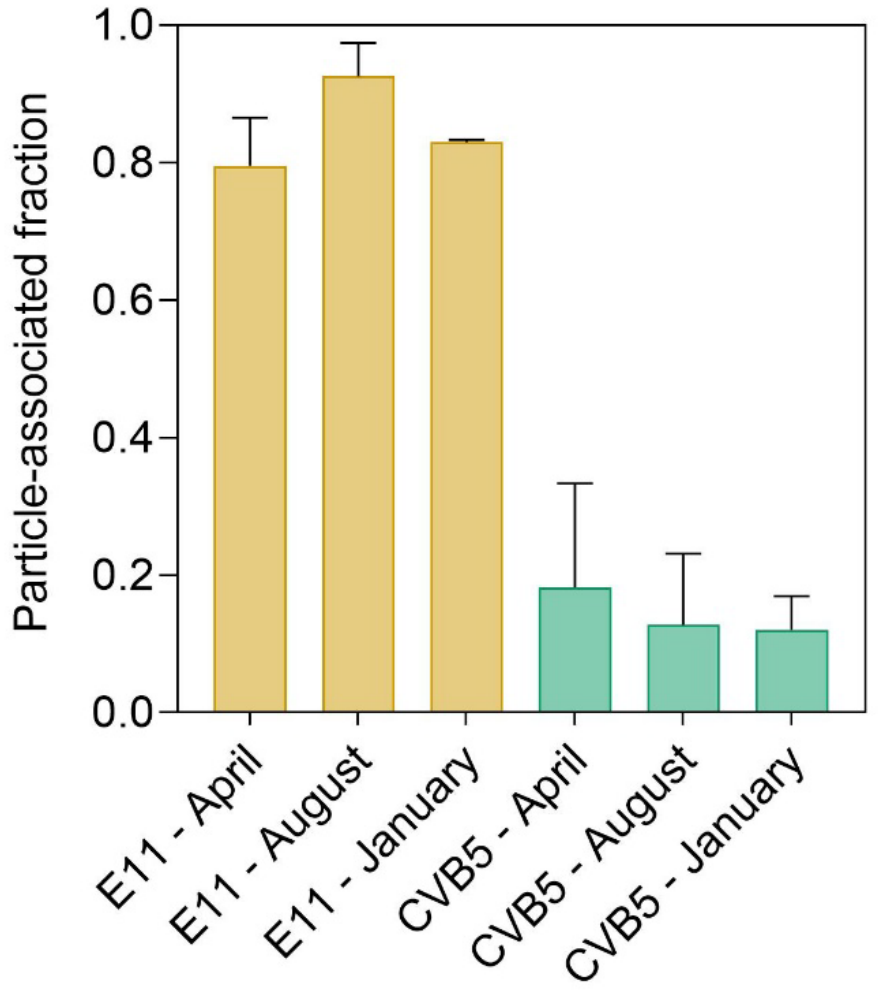
Bar plot depicting the mean particle-associated fraction for E11 (yellow) and CVB5 (green) in the three estuarine water samples after a 3-hour incubation at 4°C. The particle-associated fraction was calculated as described in Equation 1. Error bars depict the range of duplicates.

### 3.2. Decay differs between EV types and water fractions

Decay curves were obtained for both EV types from batch microcosm experiments. Figure 3 shows representative decay curves for E11 and CVB5 in the April water sample incubated at 22°C. The complete set of decay curves for all estuarine water samples and incubation temperatures is provided in the Supplementary Material (Supplementary Figures S2 and S3). The titer of both EV types decreased over time and was consistent with first-order decay. However, the two virus types exhibited different decay patterns in this water sample. For E11 (Figure 3A), similar decay was observed in both liquid and solid fractions, reaching a decrease in virus titer of around 3-log_10_ over 96 hours. In contrast, CVB5 (Figure 3B) exhibited a decay of approximately 2-log_10_ in the liquid fraction over the same period, while only minor decay occurred in the solid fraction. E11 titers also decreased in the abiotic (autoclaved) controls (Figure 3A), though to a lesser extent than in raw water. This indicates that both abiotic and biotic processes contributed to E11 decay. In contrast, abiotic decay of CVB5 was minimal (Figure 3B).

**Figure 3.**
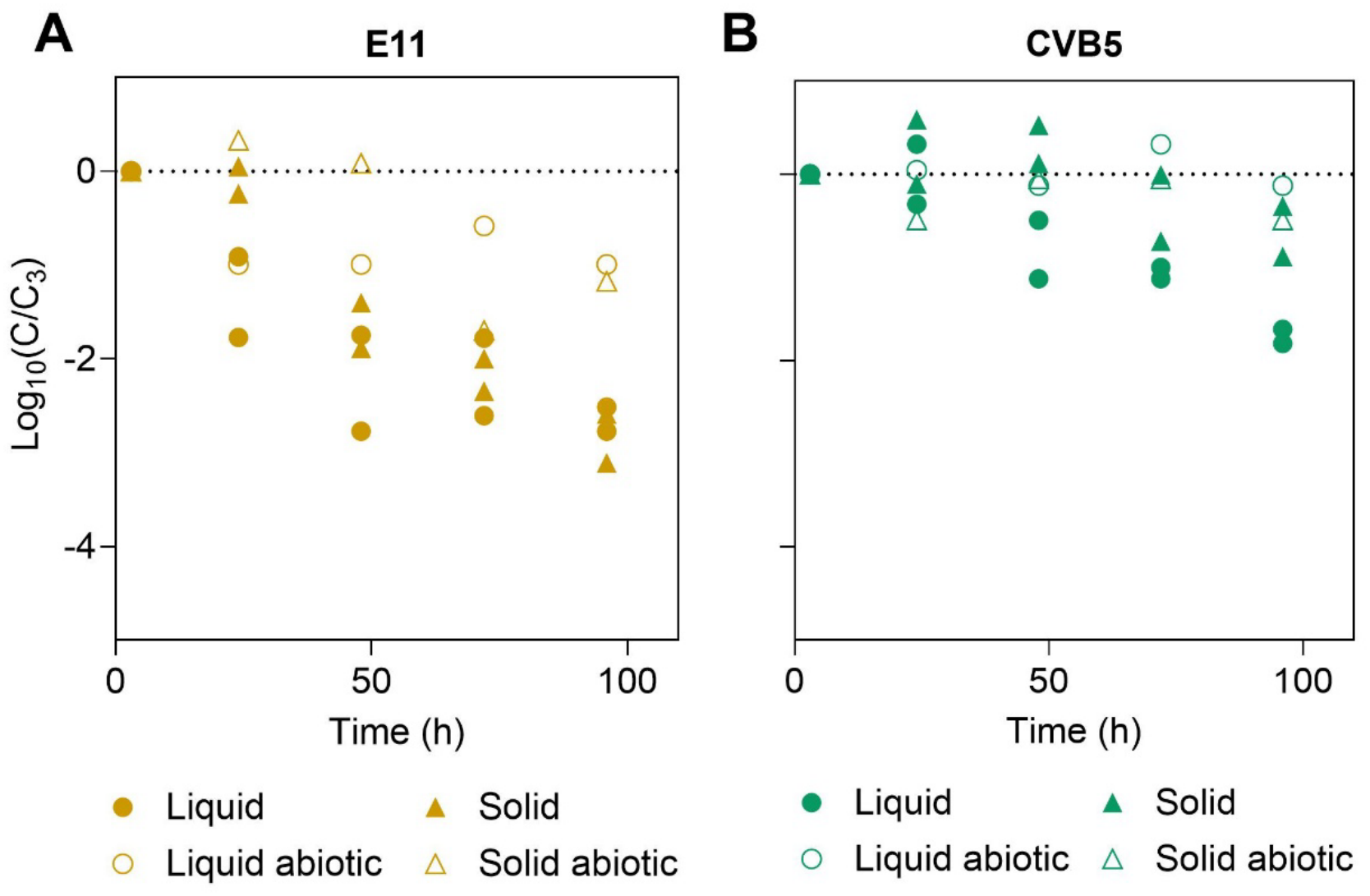
Decay of E11 (A) and CVB5 (B) in estuarine water over five days at 22°C. The solid and liquid fractions of water samples were analysed separately, as described in the Material and Methods section. Abiotic controls (autoclaved estuarine water) are depicted with open symbols. These two plots were chosen as representative examples (both in the April water sample at 22°C), the complete set of decay plots for E11 and CVB5 in the different estuarine water samples at the three different temperatures tested are provided in the Supplementary Material (Supplementary Figures S2 and S3).

Virus decay across samples, temperatures and water fractions was compared using the first-order *k*s calculated for each condition (Table 2), with the results summarized in Figure 4. When data from all conditions were considered collectively, *k* values were significantly different between the solid and liquid fractions for both E11 and CVB5 (Figure 4A and B; Wilcoxon matched-pairs signed-rank tests, *p* = 0.027 and *p* = 0.020, respectively). However, the direction and magnitude of these differences varied among EV types, water samples and temperatures. Comparison between the two EV types (Figure 4C and D) revealed that E11 displayed significantly higher *k* values in the solid fraction than CVB5 (Wilcoxon matched-pairs signed-rank tests, *p* = 0.004), while no significant differences were observed between EV types in the liquid fraction (Wilcoxon matched-pairs signed-rank tests, *p* = 0.50).

**Figure 4.**
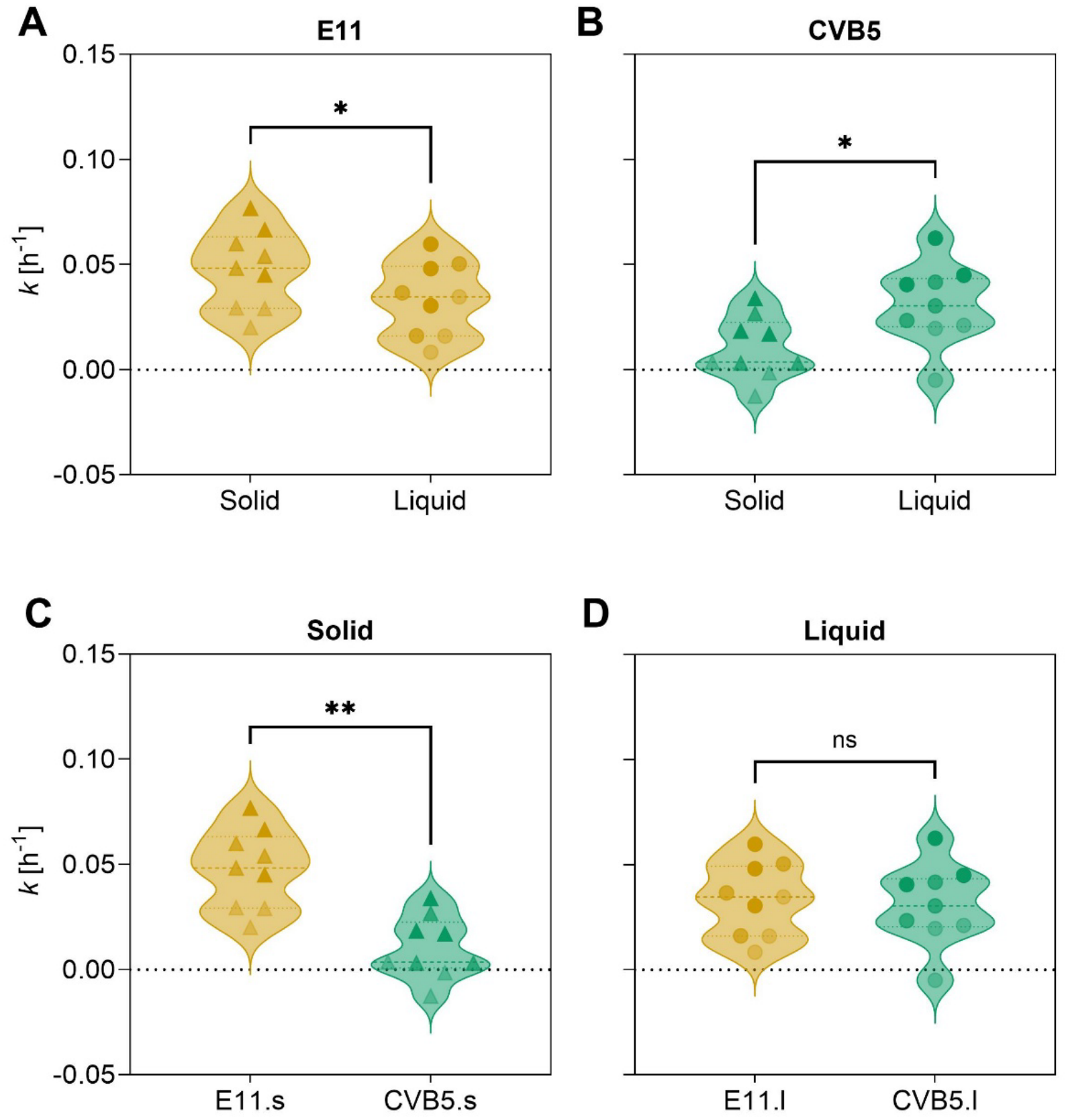
First-order ks in the solid and liquid fractions of raw estuarine water samples for E11 (A) and CVB5 (B). Comparison of k values between the two EV types in the solid (C) and liquid (D) fractions of estuarine water samples. Data from all three estuarine water samples and the three incubation temperatures (8, 15 and 22°C) are included. Symbols with different color intensities indicate incubation temperature, with lighter shades representing lower temperatures. The dashed line in each violin plot represents the median while the dotted lines represent the quartiles. Statistical differences were assessed using Wilcoxon matched-pairs signed-rank tests. * indicates p < 0.05, ** indicates p < 0.01.

Additional experiments performed in solids-removed estuarine water (Supplementary Figure S4) showed that both E11 and CVB5 also decayed in the absence of particles, albeit at a slower rate. These results indicate that the decay observed in the liquid fraction of the standard microcosms was at least partly due to inactivation, rather than loss from the liquid fraction by continued adsorption onto particles.

### 3.3. Both microbial and abiotic processes contribute to virus decay

In most samples and conditions tested, *k* values in raw estuarine water exceeded those in autoclaved water (Table 2 and Supplementary Figure S5), suggesting that microbial inactivation accounts for part of the observed virus decay in both the solid and liquid fractions. To compare the contributions of abiotic and microbial processes, microbial virus inactivation was estimated from the *k* values determined in raw and autoclaved estuarine water as described in Equation 3 (Figure 5). For E11, the mean estimated *k_microbial_* across all samples and temperatures was greater than *k_abiotic_* in both the solid and liquid fractions, suggesting that microbial processes are the main contributors to E11 decay. Similarly, microbial inactivation dominated the decay of CVB5 in the liquid fraction, whereas *k_microbial_* and *k_abiotic_* were both negligible in the solid fraction.

**Figure 5.**
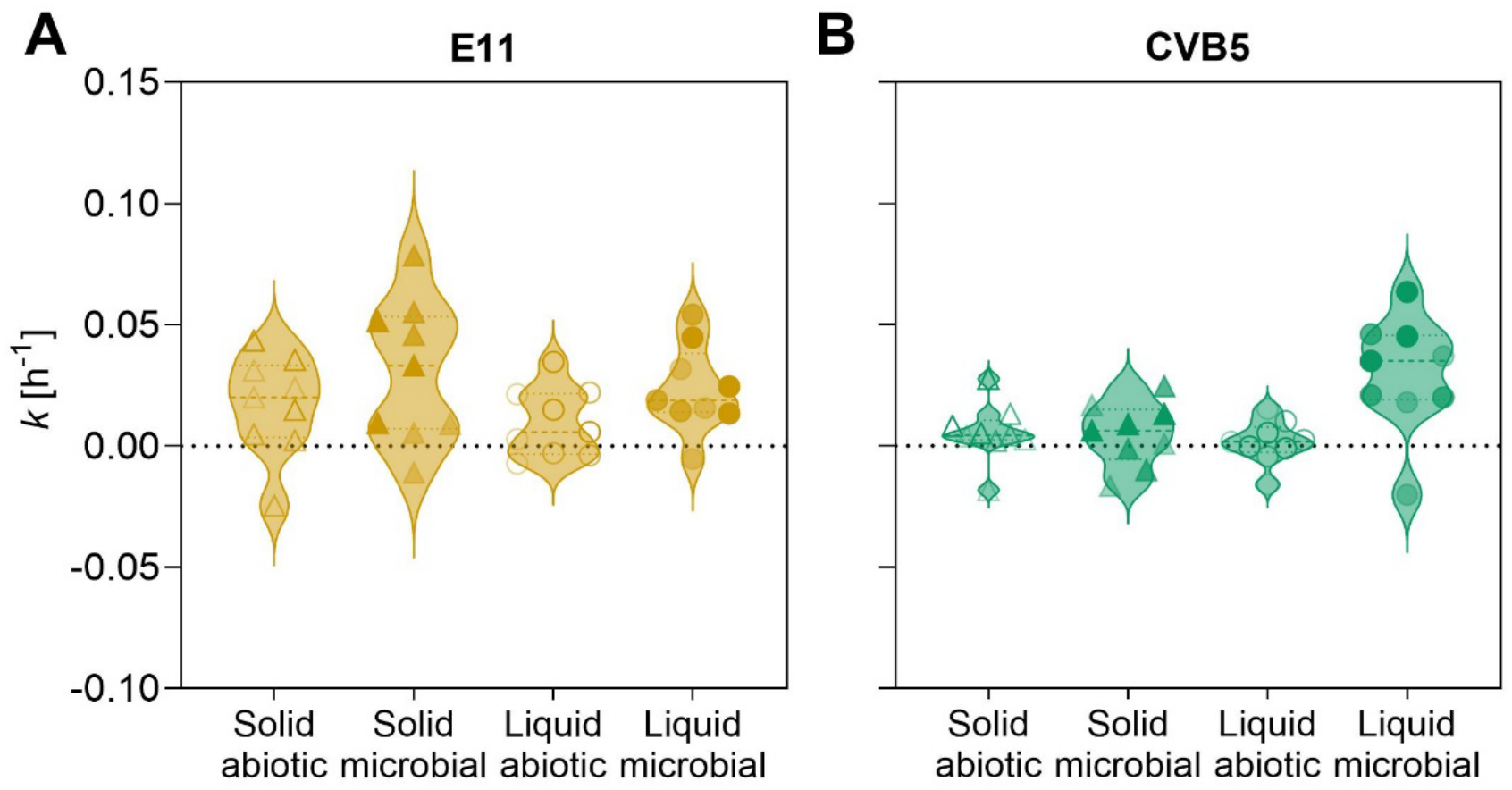
Violin plots showing the abiotic and microbial k values in the solid and liquid fractions of estuarine water samples for E11 (A) and CVB5 (B). Microbial k values were estimated by Equation 3. Data from all three estuarine water samples and the three incubation temperatures (8, 15 and 22°C) are included. Symbols with different color intensities indicate incubation temperature, with lighter shades representing lower temperatures. The dashed line in each violin plot represents the median while the dotted lines represent the quartiles.

### 3.4. Warmer temperatures enhance virus decay in both water fractions

In all water samples tested, virus decay was modulated by temperature (Figure 6). For both E11 and CVB5, *k* values generally increased with incubation temperature in both the solid and liquid fractions of raw estuarine water. This trend was observed across the three estuarine water samples, except for E11 in the solid fraction of the sample collected in August, in which the highest *k* was observed at 15°C rather than at 22°C.

**Figure 6.**
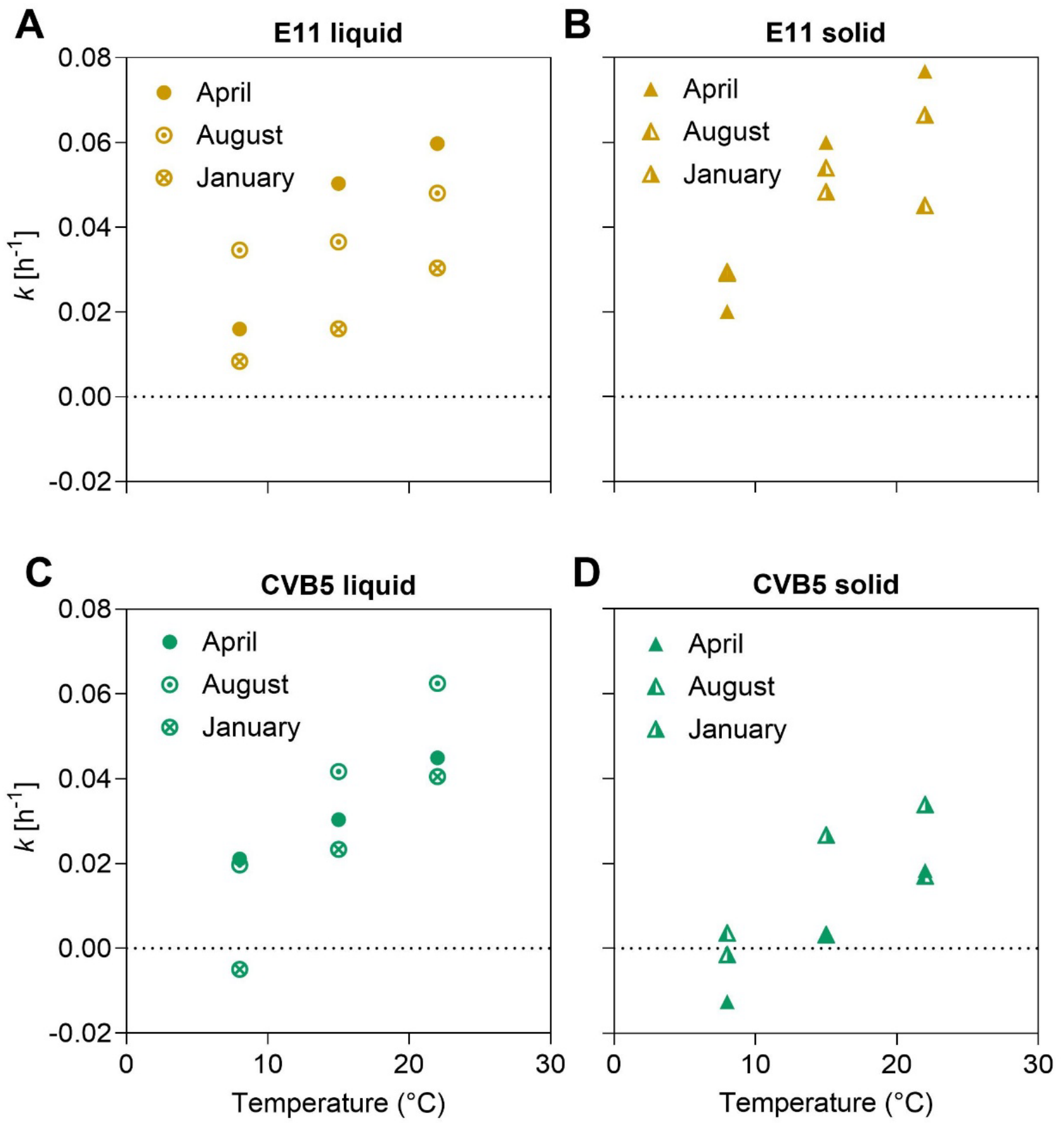
ks plotted by temperature for E11 (A, B) and CVB5 (C, D) in the three different raw estuarine water samples. Symbols indicate season and water fraction, with round symbols depicting liquid fractions and triangular symbols depicting solid fractions.

In contrast to the consistent increase in total decay with temperature, the responses of the abiotic and microbial components to temperature were more variable (Supplementary Figures S6 and S7). The values of *k_abiotic_* and *k_microbial_* increased with temperature for some virus-fraction combinations (E11 abiotic decay in the liquid fraction, CVB5 abiotic decay in the solid fraction and CVB5 microbial decay in the liquid fraction), while the other combinations showed no clear temperature trends.

### 3.5. TSS/salinity are associated with changes in the decay of freely suspended viruses

*k*s were additionally examined as a function of TSS and salinity at each incubation temperature in the liquid fraction (Figure 7). Because TSS and salinity were correlated (Table 1), their influence on viral decay could only be observed jointly. The three water samples were therefore classified as having low, medium or high TSS and salinity, corresponding to the January, April and August samples, respectively. For E11, the highest *k* values were observed at intermediate TSS and salinity levels, whereas CVB5 showed a different pattern, with *k* values increasing with TSS and salinity.

**Figure 7.**
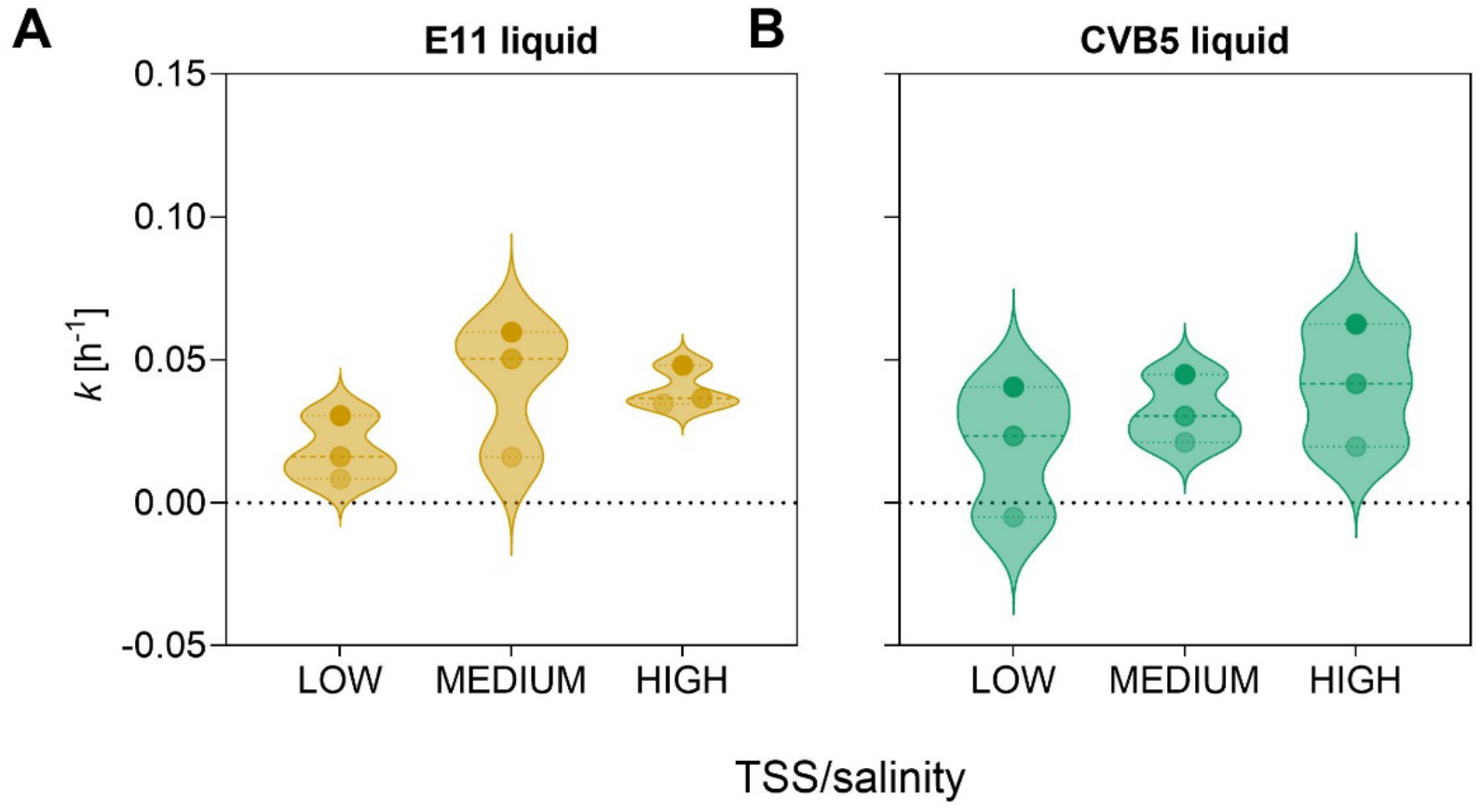
Liquid fraction ks plotted according to TSS/salinity for E11 (A) and CVB5 (B) at the three different temperatures tested. TSS/salinity levels are classified as low (January sample), medium (April sample) and high (August sample). Data from all three estuarine water samples and all three incubation temperatures (8, 15 and 22°C) are included. Symbols with different color intensities indicate incubation temperature, with lighter shades representing lower temperatures. The dashed line in each violin plot represents the median while the dotted lines represent the quartiles.

Taken together, the observations regarding the effects of EV type, water fraction and sample-specific physicochemical parameters on virus decay motivated the development of a quantitative regression model. The model was designed to evaluate the relative contributions of EV type, temperature, water fraction, TSS and salinity to EV *k*s.

### 3.6. Modelling of decay rate constants

To quantify the relative contributions of these parameters to decay, the per condition *k*s (Table 2) were analyzed using random-effects meta-regression. Three effects emerged as drivers of decay as they remained stable in both model formulations (with and without a random intercept for estuarine water sample, Figure 8A). These were temperature (+0.022 h^-1^ per 10°C, *p* < 0.001), EV type (E11 inactivating faster than CVB5, *p* < 0.001) and the fraction x EV type interaction (*p* < 0.001), showing that E11’s faster decay is due to its adsorption state (Figure 8B). These drivers remained significant under conservative small-sample references (a strict t-distribution with two degrees of freedom and a cluster bootstrap over the three water samples, Figure 8A), (temperature *p* = 0.025, EV type *p* = 0.024, fraction x EV type *p =* 0.048), whereas the water fraction effect did not (*p* = 0.072). They were also stable out of sample, as when we withheld either an entire estuarine water sample or all samples incubated at a given temperature, the same four-term structure was re-selected as the best model in all folds and its refitted coefficients predicted the held-out rates with a cross validated R^2^ of 0.56 and 0.67, respectively (see Supplementary Methods section of the Supplementary Material).

**Figure 8.**
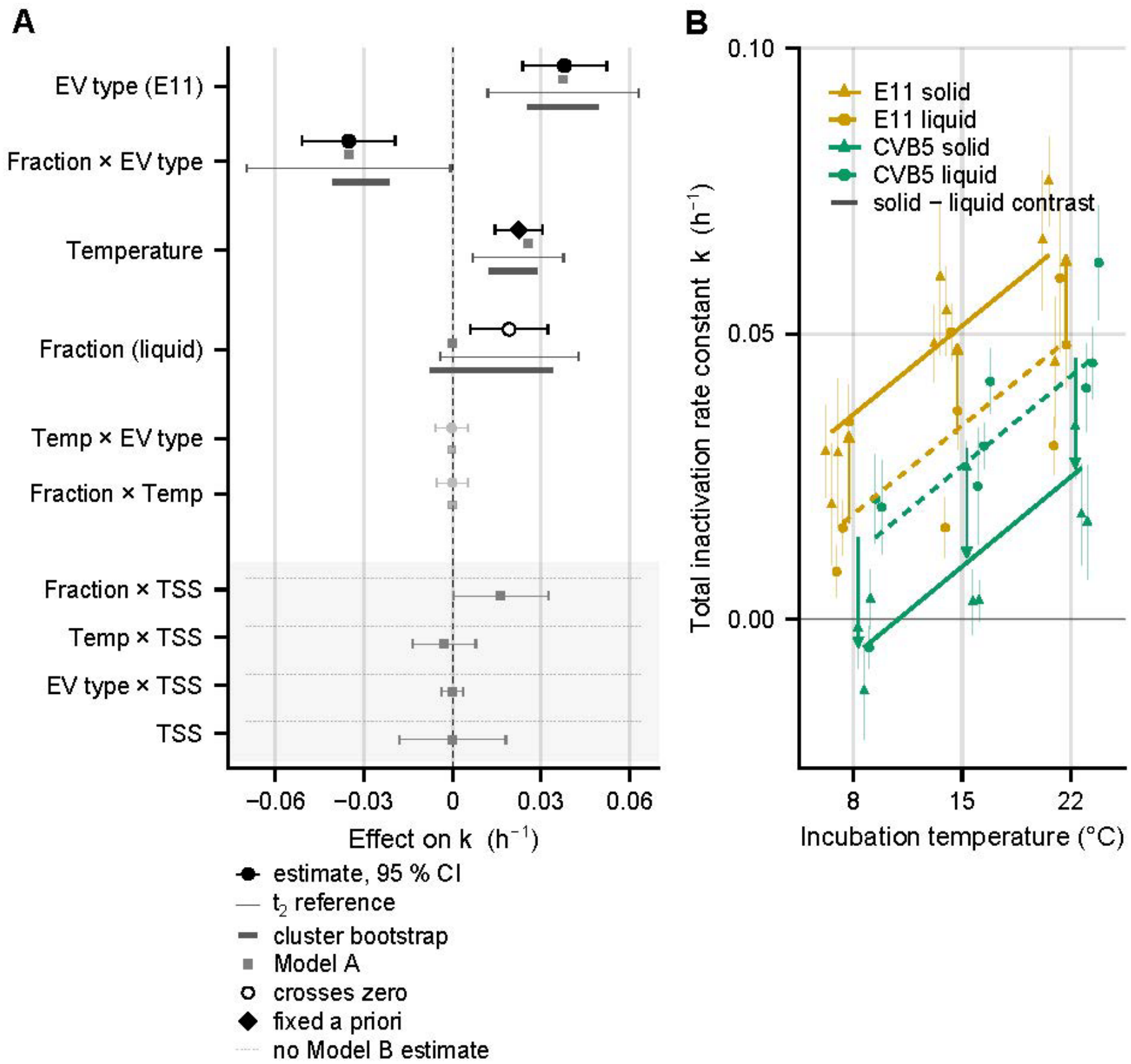
Temperature, EV type and the interaction between water fraction and EV type are identified as drivers of inactivation. (A) Effects on k for each term. The top row shows the model averaged (those that fall within 4 ΔAICc) coefficient with a 95% normal interval, which probes whether the estimate depends on the chosen structure. The second row shows the single-structure Restricted Maximum Likelihood (REML) coefficient with a t-distribution of two degrees. Third row (in grey) a 4000 resample pairs cluster bootstrap percentile interval, resampling the three water samples with replacement and refitting, showing whether the term survives another draw of three Loire water samples, bootstrap intervals are shown. Last row represents model A, the unblocked model. (B) All 36 measured ks set against incubation temperature, with stage-1 SE, jittered within temperature by water sample. Lines are the population level fitted values of model B (solid lines = particle-associated, dashed lines = freely suspended). The arrows indicate the particle-associated vs freely suspended contrast at 15°C, which accounts for +0.016h^-1^ for E11 (association with particles costs persistence) and –0.019 h^-1^ for CVB5 (association with particles increases persistence). The contrasts are drawn the same at all temperatures as the model does not carry a fraction x temperature term.

Conceptually we considered two virus fractions: a particle-associated and a freely suspended fraction. If these two fractions no longer exchange virus particles after equilibrating or if the fractions exchange virus particles on a timescale that far exceeds the decay timescale, we can treat these two fractions as independent within and near the experimental temporal bounds (Equation 5). Assuming this holds, we found that at the measured particle-associated/freely suspended split (E11 ≤ 0.8 particle-associated CVB5 0.2, Figure 2) the 96-hour residual infectious fraction is 1.7 x 10^-2^ for E11 (t_90_ *≤* 53 h) against 1.2 x 10^-1^ for CVB5 (t_90_ ≤ 104 h), a *∼* 7-fold difference (Figure 9). As association with particles depends on various factors outside of our control, we show additionally that across the full range of solid fractions (the range [0, 1]) the decay remains disjointed as 96-h survival spans between 1.0 x 10^-2^ and 4.4 x 10^-2^ for E11, and between 5.6 x 10^-2^ and 3.55 x 10^-1^ for CVB5. This indicates that CVB5 out-persists E11 at almost any combination of particle-associated fractions (Supplementary Figure S8).

**Figure 9.**
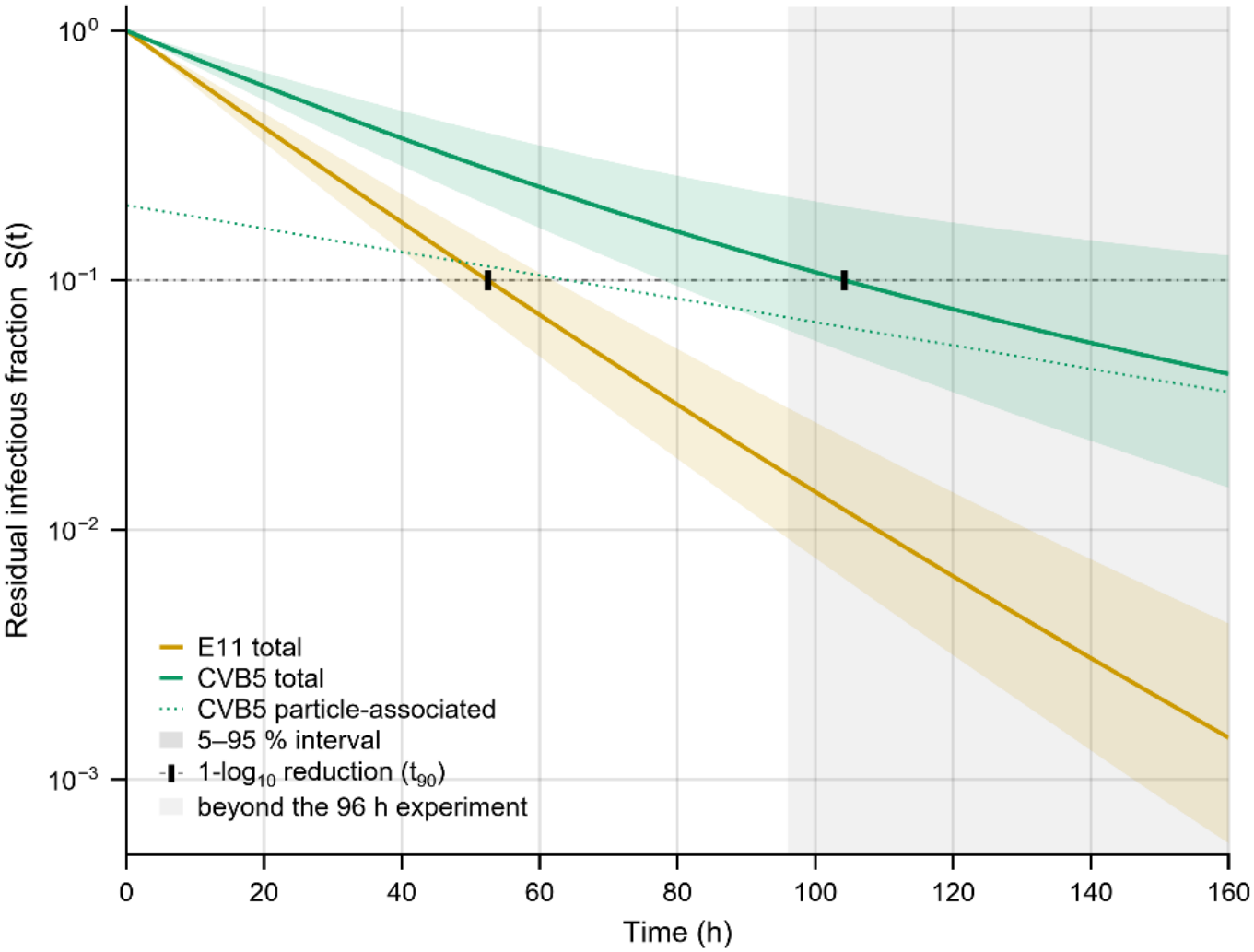
Attachment shortens E11’s persistence but protects CVB5. Two fraction survival at 15°C on a log scale survival axis. Solid lines represent the total survival over both fractions, with the shaded bands the 5-95% Monte-Carlo intervals over the decay-parameter covariance and the measured f. The dotted green curve is CVB5’s particle associated fraction by itself, which is the slow fraction that produces a long surviving tail. Black ticks indicate the time needed for both CVB5 and E11 to reach a 1-log_10_ reduction (90%). Grey shading represents a region in time beyond the experiment, which is where the time to 90% reduction of CVB5 lies.

## 4. DISCUSSION

Here, we investigated how contrasting environmental conditions influence the partitioning and persistence of two EV types in estuarine water from the Loire. Our findings show that the environmental fate of EVs depends on the interplay between viral characteristics, association with particles and environmental conditions. E11 and CVB5 exhibited distinct partitioning and decay patterns, highlighting that the influence of environmental factors on viral persistence is not uniform across EV types. Temperature was an important determinant of decay, while the relative contributions of abiotic and microbial processes varied with virus type, water fraction and sample characteristics. Our quantitative modelling approach further identified key predictors of viral decay and highlighted virus-specific differences in the effects of particle association. Together, these findings provide insights into the processes influencing enteric virus persistence in estuarine environments and their potential implications for viral contamination in shellfish-growing areas.

### Solid-liquid partitioning differs between EV types

E11 consistently showed a greater particle-associated fraction than CVB5 across the three estuarine water samples, despite some within-virus variability. This difference in partitioning between EV types may reflect variations in their capsid surface properties, which can influence interactions with suspended particles. Viral adsorption to particles involves a combination of electrostatic and hydrophobic interactions, and their relative contributions depend on the physicochemical properties of both the viral capsid and the particle surface, as well as the surrounding water chemistry (Armanious et al., 2016). Although we did not directly characterize these properties in our study, differences in capsid surface chemistry represent a plausible explanation for the distinct partitioning patterns observed. Further investigations combining viral capsid and particle characterization could help clarify the mechanisms underlying virus-specific partitioning in estuarine waters.

Two methodological considerations should be taken into account when interpreting these results. First, partitioning experiments were conducted at a single spiked virus concentration. Although previous work on virus-particle interactions has reported that adsorption rates do not vary significantly with virus concentration (Tao et al., 2016), this does not exclude the possibility that partitioning could differ at other concentrations under our experimental conditions. Second, our estimates of particle association were based on the recovery of infectious virus following elution from the solid fraction. As elution efficiency for EVs can be incomplete and depends on the method and water matrix (Monpoeho et al., 2001), the measured particle-associated fraction may underestimate the actual proportion of infectious viruses associated with particles.

Overall, our findings suggest that the partitioning of infectious enteric viruses cannot necessarily be inferred from the behavior of a single representative virus. Virus-specific differences should be therefore considered when investigating the partitioning of infectious viruses in estuarine waters.

### Association with particles has virus-specific effects on EV decay

Beyond determining how viruses partition between the solid and liquid fractions, association with particles can also influence viral decay. Previous studies conducted in estuarine waters have reported greater stability of EVs when associated with suspended particles or sediments than when freely suspended in water (Rao et al., 1984; Schaub and Sagik, 1975; Smith et al., 1978). Several mechanisms have been proposed to explain this protective effect, including physical trapping of viruses within the particle matrix, stabilization of the viral capsid, or reduced exposure to inactivating agents (Gerba, 2005). However, our results suggest that particle association does not necessarily enhance the stability of all EVs. While CVB5 showed higher stability in the solid than in the liquid fraction, the effect of particle association on E11 varied across water samples and temperatures. Furthermore, although both EV types exhibited similar decay in the liquid fraction, E11 showed significantly higher decay rates than CVB5 in the solid fraction. Together, these observations suggest that the consequences of particle association for viral stability are virus-specific.

One possible explanation is that interactions with solid particles may have different effects on virus stability depending on the properties of both the particle surfaces and the viral capsid. Rather than protecting viruses, these interactions may contribute to capsid disruption and loss of infectivity. For example, Murray and Laband (Murray and Laband, 1979) showed that adsorption of poliovirus type 1 onto some inorganic surfaces substantially reduced its infectivity and suggested that interactions with specific surfaces could induce the physical disruption of virions. Although this mechanism has not been investigated in our study, it illustrates that interactions with particles do not necessarily always preserve viral infectivity.

Particle association may also modify the exposure of viruses to microbial decay processes. Previous studies have shown that bacteria and protists can modulate EV stability via the release of extracellular proteolytic enzymes (Cliver and Herrmann, 1972; Corre et al., 2022) or polymeric substances (Waldman et al., 2017), as well as through protist grazing (Olive et al., 2020). Microbial decay of EVs was found to depend strongly on virus type (Cliver and Herrmann, 1972; Corre et al., 2022; Meibom et al., 2026) and to a lesser extent on microbial community composition (Morales et al., 2026; Romanenko et al., 2025). In particular, Meibom et al. (Meibom et al., 2026) reported greater susceptibility of E11 than CVB5 to extracellular proteases. In estuarine environments, particle-associated bacterial communities can differ in composition from free-living communities (Urvoy et al., 2022). Moreover, higher extracellular protease activity has been reported in particle-associated than in free-living bacterial communities in other aquatic systems (Grossart et al., 2007). Consequently, when associated with particles, viruses may be exposed to different microbial species, extracellular compounds and levels of enzymatic activity.

In our study, the estimated contribution of microbial processes to E11 decay was similar in the solid and liquid fractions, despite potential differences between their associated microbial communities. In contrast, microbial processes contributed more to CVB5 decay in the liquid than in the solid fraction. This difference may reflect contrasting exposure or susceptibility to free-living and particle-associated microorganisms and their extracellular products. However, as we did not characterize microbial community composition and activity in this study, the mechanisms underlying these patterns remain uncertain.

Taken together, our results suggest that the effect of particle association on EV persistence may result from a balance between physical interactions and exposure to microbial and abiotic inactivating processes, and that the consequences of this interplay depend on the virus type. Further studies combining characterization of particle-associated and free-living microbial communities, extracellular enzyme activity and viral capsid properties would help clarify the mechanisms underlying the contrasting persistence patterns of E11 and CVB5.

### Drivers of EV decay in estuarine water

Among the physicochemical parameters assessed in our study, temperature was an important modulator of EV decay, with decay rates increasing with incubation temperature in both the solid and liquid fractions for both EV types. This is consistent with previous studies showing that higher temperatures accelerate EV decay in aquatic environments (Bertrand et al., 2012; Hurst et al., 1989; Lo et al., 1976). In addition to temperature, decay rates differed between the three estuarine water samples. However, because TSS and salinity covaried across these samples, their individual effects could not be distinguished. We therefore cannot determine whether the observed differences in decay were related to either parameter or to their combined variation.

Nevertheless, both are important characteristics of the Loire estuary, where salinity and suspended particle concentrations vary substantially with river discharge and estuarine dynamics. Previous studies have reported contrasting effects of these environmental characteristics on viral persistence. As described above, association with suspended particles or sediments can enhance EV persistence, although the extent of this effect varies among viruses and aquatic environments. Salinity can also influence viral stability, but its effects appear to be variable: some studies have reported enhanced persistence at higher salinity (Kevill et al., 2025; Salo and Cliver, 1976), whereas others found no significant effect (Lo et al., 1976). More broadly, a meta-analysis by Boehm et al. (Boehm et al., 2019) found that viral decay rates varied with water type, with generally higher rates reported in estuarine than in freshwater systems. Hurst et al. (Hurst et al., 1989) also identified several water characteristics associated with viral inactivation rates, including hardness and conductivity, turbidity and suspended solids, and the capacity of water samples to support bacterial growth. These findings underline the complexity of viral persistence in natural waters, which is influenced by multiple physicochemical and biological characteristics, and whose relative contributions may vary between aquatic environments.

Our meta-regression identified temperature, EV type and the interaction between EV type and water fraction as important predictors of viral decay, with these effects remaining supported under extensive cross validation. In particular, the interaction indicates that the effect of water fraction on decay differed between the two EV types. This finding has implications for environmental modelling, as applying common partitioning and decay parameters across different EV types may not adequately represent their distinct environmental stability. Our study provides experimental estimates of these parameters in Loire estuarine water, which can help refine the parameterization of models describing viral fate and transport. Although previous studies have also identified virus type, temperature and water matrix characteristics as important factors influencing EV stability (Kline et al., 2022), our results further support the need to account for virus-specific differences in decay between solid and liquid fractions.

Seasonal changes in river discharge and tidal conditions influence salinity and suspended particle concentrations, thereby modifying the physicochemical characteristics of estuarine waters (Marchand, 1993). In the Loire estuary, winter generally corresponds to higher river discharge and stronger freshwater influence, whereas lower discharge during summer favors seawater intrusion and higher salinity (Grasso and Caillaud, 2023; Marchand, 1993). These seasonal patterns were reflected in our samples, with the January water exhibiting the lowest salinity and TSS, the April water showing intermediate values, and the August water having the highest values for both parameters. Notably, the January sample was collected at high tide but nevertheless exhibited the lowest salinity, suggesting a strong freshwater influence at the time of sampling. Viral decay also differed between our water samples, particularly in the liquid fraction. At every incubation temperature and for both EV types, decay in the January water was slower than in the April and August waters. However, because the meta-regression included a single offset per water sample, it could not account for differences confined to one fraction. Nor did it identify the water characteristics responsible for the observed differences.

Beyond the conditions investigated experimentally, our results also provide some insight into how EV partitioning and persistence may vary under other estuarine conditions. Across the TSS range tested, E11 remained predominantly particle-associated, whereas CVB5 was mainly recovered in the liquid fraction. Whether substantially higher TSS concentrations would alter these partitioning patterns remains unknown. This is relevant because the relationship between particle association and viral persistence differed between the two EV types. Nevertheless, the modelling analysis predicted greater persistence of CVB5 than E11 across almost the entire range of particle-associated fractions considered. More generally, our findings suggest that increasing water temperatures may accelerate EV decay, while the effects of changes in suspended particle concentrations beyond the range investigated remain uncertain. Accounting for these virus-specific responses, together with the magnitude, timing and types of viral inputs, could help improve predictions of infectious virus occurrence in estuarine and receiving coastal waters.

### Implications for shellfish exposure

These findings improve our understanding of EV fate in estuarine ecosystems and are relevant to the assessment of viral contamination in shellfish-growing waters. Bivalve shellfish can accumulate enteric viruses from surrounding waters through filter feeding, potentially concentrating viruses even when their concentrations in the water column are relatively low. Previous studies have also reported preferential retention of particle-associated viruses by shellfish (Landry et al., 1983), suggesting that particle association may influence viral uptake. The contrasting partitioning and decay patterns observed for E11 and CVB5 may therefore have different implications for shellfish exposure. Although E11 was predominantly associated with particles, it showed greater decay in the solid fraction than CVB5. Conversely, while CVB5 was mainly recovered in the liquid fraction, it exhibited greater persistence when particle-associated. Thus, the greater particle association of E11 could favor its exposure to shellfish through particle uptake, whereas the higher stability of particle-associated CVB5 could favor its stability in the fraction potentially retained by shellfish. These findings highlight that both the distribution of viruses between solid and liquid fractions and their persistence within these fractions may be relevant to shellfish exposure. However, whether the differences observed translate into contrasting levels of viral accumulation in shellfish remains to be investigated.

These considerations are particularly relevant because hydrological conditions in shellfish-growing waters can fluctuate seasonally and in response to extreme events. Heavy rainfall events can increase the release of enteric viruses into estuarine waters through stormwater runoff and wastewater overflow (García-Aljaro et al., 2017), potentially enhancing the contamination of areas dedicated to shellfish farming. Extreme hydrological events can also modify environmental conditions relevant to viral stability (Shih et al., 2021), including suspended particle concentrations (Flöser and Hinners, 2026), salinity (Koo et al., 2026) and microbial community composition (Kan, 2018). Climate change is expected to increase the frequency and intensity of hydrological extremes (Dore, 2005), potentially increasing the variability of viral inputs and environmental conditions in estuarine waters. Understanding how these changes affect virus-specific partitioning and persistence will therefore be important for assessing the potential contamination of shellfish-growing areas by infectious enteric viruses.

## 5. CONCLUSION

This study provides insights into the factors influencing EV stability in the Loire estuary. E11 and CVB5 exhibited different partitioning and persistence patterns between solid and liquid fractions. Microbial processes contributed to viral decay, although their contribution varied between the two EV types and water fractions. Temperature also influenced viral decay, with higher temperatures generally associated with faster inactivation. Overall, our findings highlight the importance of considering virus-specific differences in partitioning and decay when assessing enteric virus persistence in estuarine environments. These results may help improve predictions of infectious virus occurrence in estuarine waters and inform assessments of potential contamination in shellfish-growing areas.

## Acknowledgments

We would like to thank everyone involved in collecting the estuarine water samples in Villes-Martin. We also thank Martin Queinnec for preparing the map of the Loire estuary and all members of the PREVIR project for their support. This work was supported by the Swiss National Science Foundation (SNSF) under the framework of the European Partnership Water4All, co-funded by the European Union’s Horizon Europe Programme under Grant Agreement No. 20WA21_216704.

## Data availability

The data and scripts supporting this study are available on Zenodo (https://doi.org/10.5281/zenodo.25324592). The R scripts used for the quantitative modelling and meta-regression analyses are available on GitHub (https://github.com/microstijn/previr-decay).

## Declaration of generative AI and AI-assisted technologies in the manuscript preparation process

During the preparation of this work the authors used Claude OPUS 4.8 and ChatGPT-6 to aid in programming and refine writing. After using these tools, the authors reviewed and edited the content as needed and take full responsibility for the content of the published article.

