## Supplemental methods, figures and tables for "Particles, Temperature and Microbes: Drivers of Enterovirus Stability in Estuarine Waters"

### SUPPLEMENTARY MATERIAL

#### Supplementary Methods

##### *Virus stock production and enumeration of infectious viruses*

Viral stocks of each EV type were prepared as previously described (Astorch-Cardona et al., 2026). Briefly, E11 was propagated in Rhabdomyosarcoma (RD) cells (ATCC CCL-136, VA, USA), whereas CVB5 was propagated in Buffalo Green Monkey Kidney (BGMK) cells (provided by the Spiez Laboratory, Spiez, Switzerland). RD cells were maintained in Dulbecco's Modified Eagle Medium (DMEM; Life Technologies, CA, USA), while BGMK cells were maintained in Minimum Essential Medium (MEM; Life Technologies, CA, USA). Both media were supplemented with 10% fetal bovine serum (FBS; Life Technologies, CA, USA) and 1% penicillin-streptomycin (Life Technologies, CA, USA). For virus propagation, the FBS concentration was reduced to 2%. Both cell lines were maintained at 37°C in a humidified atmosphere containing 5% $CO_2$.

To produce viral stocks, confluent cell monolayers were infected with the corresponding virus strain in maintenance media (2% FBS) and incubated at 37°C and 5% $CO_2$ until full cytopathic effect (CPE) was observed. The cell lysate was subjected to three freeze-thaw cycles and subsequently centrifuged at 3500 g for 10 minutes to remove cellular debris. The resulting supernatant was concentrated and buffer-exchanged into phosphate-buffered saline (PBS; Gibco - Thermo Fisher Scientific, MA, USA) using 100 kDa Amicon Ultra centrifugal filter units (Merck Millipore, MA, USA). Viral stocks were then aliquoted and stored at -80°C until use.

The infectious concentrations of E11 and CVB5 were determined using a most probable number (MPN) infectivity assay. RD or BGMK cells were grown to approximately 95% confluence in 96-well plates (Sigma-Aldrich, MA, USA). Subsequently, 10-fold serial dilutions were performed directly on the cell monolayers by adding 20 µl of sample to 180 µl of maintenance media (2% FBS), with five replicate wells per dilution. Plates were incubated at 37°C and 5% $CO_2$ for five days. Each well was then visually examined for CPE using an Olympus CKX41 inverted microscope (Evident Scientific, Hamburg, Germany). Infectious virus titers were calculated as the most probable number of cytopathic units per milliliter (MPN/ml) from the number of CPE-positive wells using the R package *MPN* (Ferguson and Ihrie, 2018). The assay limit of quantification (LOQ) was set to one positive well out of five replicates at the highest dilution tested and corresponded to 90.4 MPN/ml. Experiments were conducted using two independently produced virus stock generations.

#### *Total Suspended Solids (TSS) quantification*

Total suspended solids (TSS) were quantified gravimetrically. Briefly, approximately 200 ml of water were filtered through pre-conditioned 0.45 µm mixed cellulose ester filters (Merck Millipore, MA, USA). Prior to use, filters were dried at 105°C for at least 2 hours, cooled in a desiccator and weighed. The exact filtered volume was recorded for each sample. After filtration, filters were rinsed three times with 20 ml of deionized water and dried at 105°C overnight. Subsequently, filters were cooled in a desiccator for at least 4 hours and reweighed. TSS concentrations were calculated as follows:

$$TSS = \frac{Final\ weight - Initial\ weight}{Filtered\ volume}$$

Measurements were performed in triplicate and the mean value was used for subsequent experiments.

#### *Cross validation*

To ensure our model can be used to predict out-of-sample (e.g. the ability to predict unseen datums), we employed two cross validation methods. First, to test interpolation and extrapolation of the temperature response, we held out an entire temperature ($R^2$ = 0.67, RMSE 42% below predicting the mean rate), which is interpolation for 15°C and extrapolation for 8 and 22°C, showing real ability of the model to predict total decay rate constants ($k$, $h^{-1}$) at unseen temperatures. Second withholding entire estuarine samples ($R^2$ = 0.56, RMSE 34% below predicting the mean rate) shows that the effects are not reliant on a single water sample, as the total $k$ model with one of the samples missing can still predict that sample’s rates. The total inactivation model can thus extrapolate and interpolate to unseen temperatures, and (given temperature, EV type and water fraction) we can predict total $k$ in other samples of this estuary without refitting. In contrast, the models for microbial and abiotic decay did not generalize and were shown to be barely better than their mean under sample holdout ($R^2$ = 0.15/0.04) and worse under temperature holdout ($R^2$ = −0.7/−1.05). Predictive use was therefore restricted to total decay.

In the preceding paragraph, we re-fit the coefficients of a model structure that was chosen by fitting all 36 rates. To test the structure and not the coefficients under holdouts, we re-run the entire AICc structure search inside each fold, showing the same four term structure comes out on top in six out of six folds (three for temperature and three for water sample) for total decay. When microbial and abiotic inactivation were allowed to choose a model structure under holdout, the model structure was not conserved (two and none of the six cases, respectively). The drivers of total decay we identify through the model are (and microbial and abiotic are not) therefore reproducible under holdout as a model structure and as the coefficients of the model structure.

We kept the temperature - decay relation linear during cross validation, and in the models in general, as a linear model was a better fit, as explained in the next subsection.

##### *Arrhenius or linear temperature relations?*

As temperature can be fitted in various ways, we initially fitted an Arrhenius across the three temperatures which returned a low activation energy ($E_a$ = 45 kJ $mol^{-1}$, 95% CI 31–65; $Q_{10} \approx 1.9$). This result agrees with the meta-analytic temperature sensitivity of enteric viruses below 50 °C as described by Bertrand et al. (Bertrand et al., 2012). The Arrhenius form is however not preferred, as it fitted worse than a linear temperature response within range ($\Delta AICc = +4.5$) and extrapolated worse to held out temperatures, likely as the measured response is mildly saturating instead of accelerating as the Arrhenius form imposes. We therefore used the linear temperature response within the validated 8 to 22°C range and did not extrapolate beyond it.

##### *Contrasts between fractions and EV types, and their standard errors (SE)*

The model is coded with the solid fraction and CVB5 as reference levels, so several quantities of interest are linear combinations of coefficients. Each was evaluated at 15°C, identical to the implementation of meta-regression in metafor (Viechtbauer, 2010). Each contrast is reported a) under the single-structure Restricted Maximum Likelihood (REML) fit of the selected model, b) under the $\Delta AICc \leq 4$ model average and c) under a per-water estimator that computes each contrast separately in each water sample and compares the mean of the three to $t(2)$, such that the spread between waters is itself the SE and only its $t(2)$ column is interpretable (see also the section below).

##### *Small-sample reference distributions*

Three estuarine water samples support two degrees of freedom for any quantity that varies only between them. Each coefficient was reported against three references. a) the REML SE against a standard normal, b) the same SE against $t$ on two degrees of freedom, treating the water sample as the replicated unit and c) a pairs cluster bootstrap over the three samples, 4000 resamples under a fixed seed, taking inspiration from Cameron and Miller (Cameron and Miller, 2015). The bootstrap is reported as an interval. The coefficients quoted in section 3.6. of the main text, +0.022 $h^{-1}$ per 10°C with $p < 0.001$, are the model-averaged estimates against the normal reference (the top row of each term in Figure 8A). The small-sample values in the same paragraph, 0.025, 0.024, 0.048 and 0.072, are the deployed REML coefficients against $t(2)$ (the third row).

### Supplementary Figures

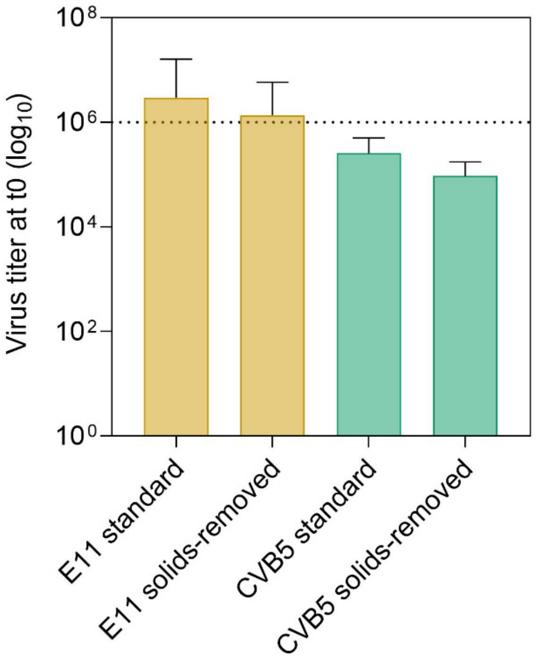


*Supplementary Figure S1. Log-transformed titers of E11 (yellow) and CVB5 (green) at t0 in standard (measured in the solid and liquid fractions) and solids-removed (measured in the liquid fraction) microcosms. The dotted line indicates the target spiking titer. Bars represent the mean titer of three independent replicates (with duplicate samples for standard microcosms), and error bars indicate the range of replicates.*

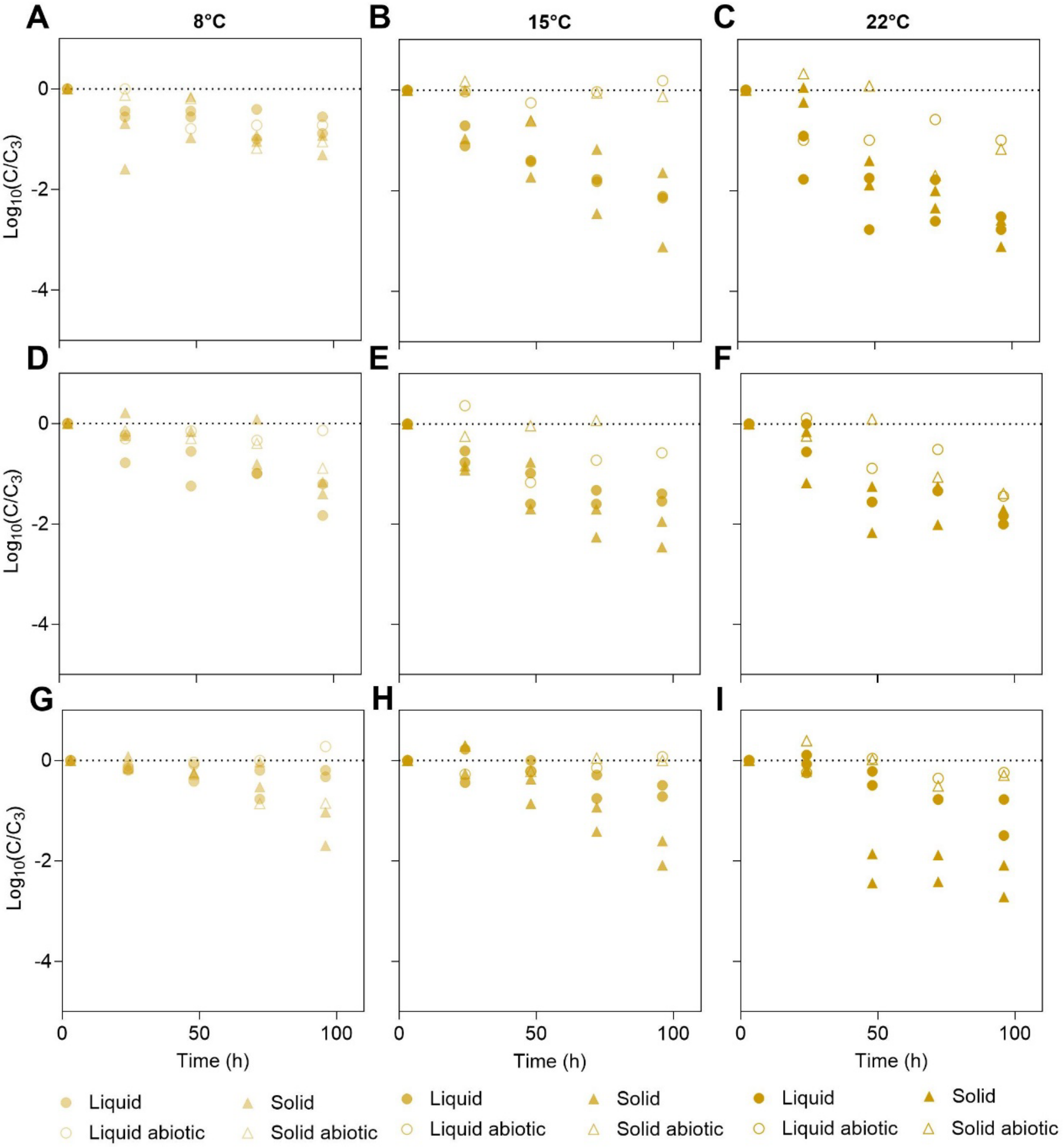



*Supplementary Figure S2. Decay of E11 in estuarine water over five days at 8°C (A, D, G), 15°C (B, E, H) and 22°C (C, F, I), in the April (A, B, C), August (D, E, F) and January (G, H, I) samples. The solid and liquid fractions of water samples were analysed separately, as described in the Material and Methods section. Abiotic controls (autoclaved estuarine water) are depicted with open symbols.*

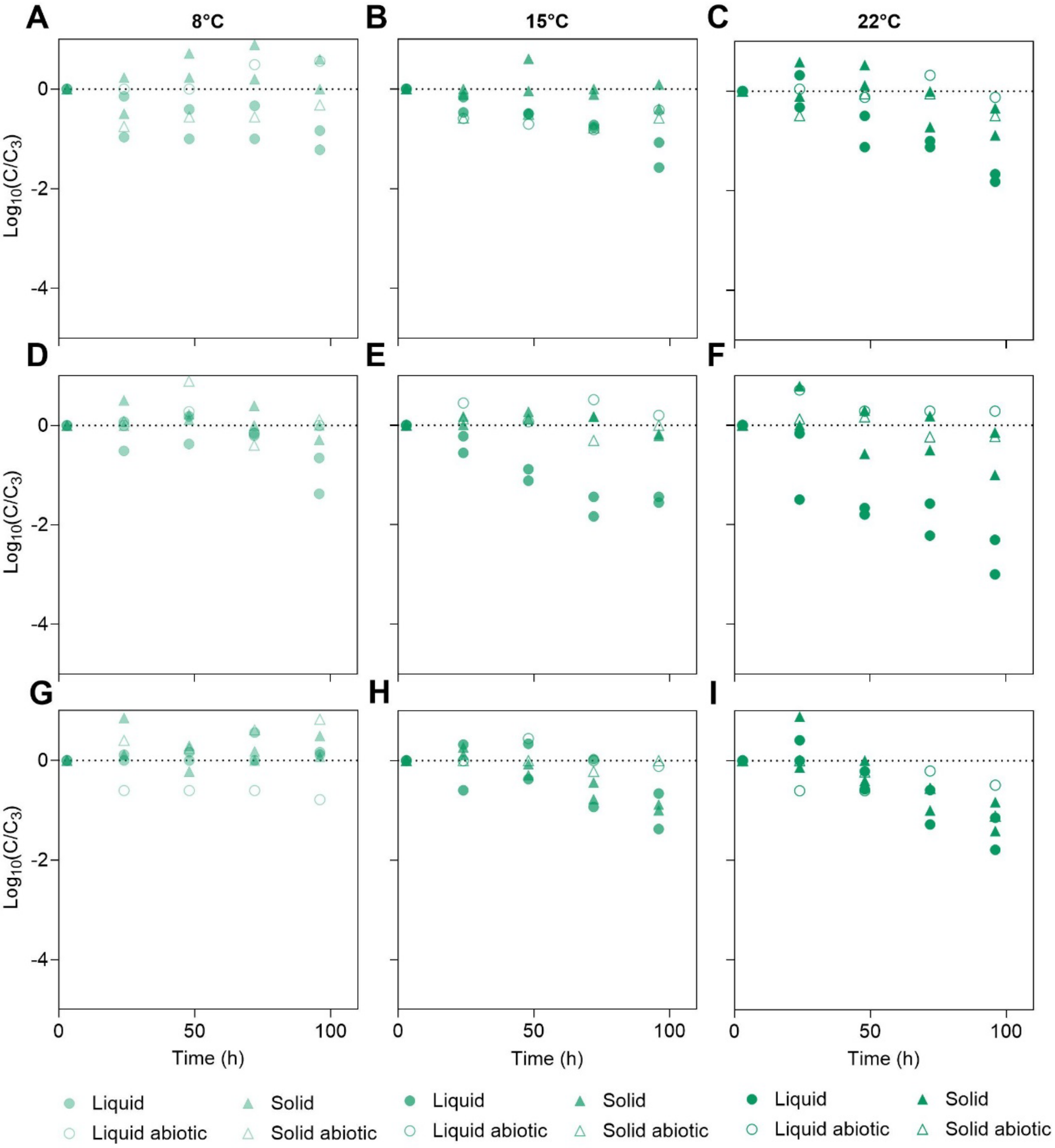



*Supplementary Figure S3. Decay of CVB5 in estuarine water over five days at 8°C (A, D, G), 15°C (B, E, H) and 22°C (C, F, I), in the April (A, B, C), August (D, E, F) and January (G, H, I) samples. The solid and liquid fractions of water samples were analysed separately, as described in the Material and Methods section. Abiotic controls (autoclaved estuarine water) are depicted with open symbols.*

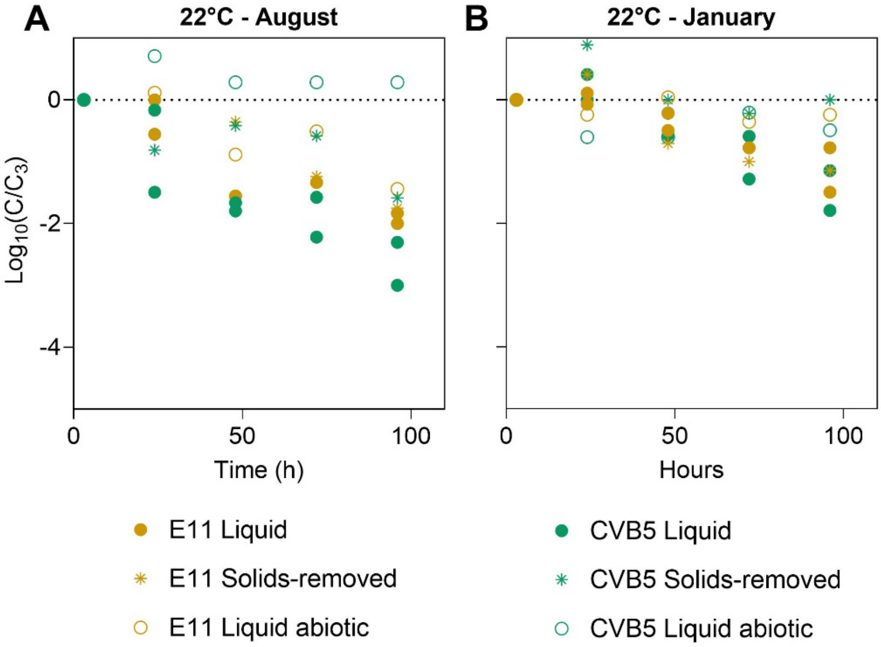


*Supplementary Figure S4. Decay of E11 and CVB5 in the liquid fraction of estuarine water over five days at 22°C in the samples collected in August (A) and January (B). Decay in the liquid fraction of solids-removed microcosms is depicted with a star symbol. Abiotic controls (autoclaved estuarine water) are depicted with open symbols.*

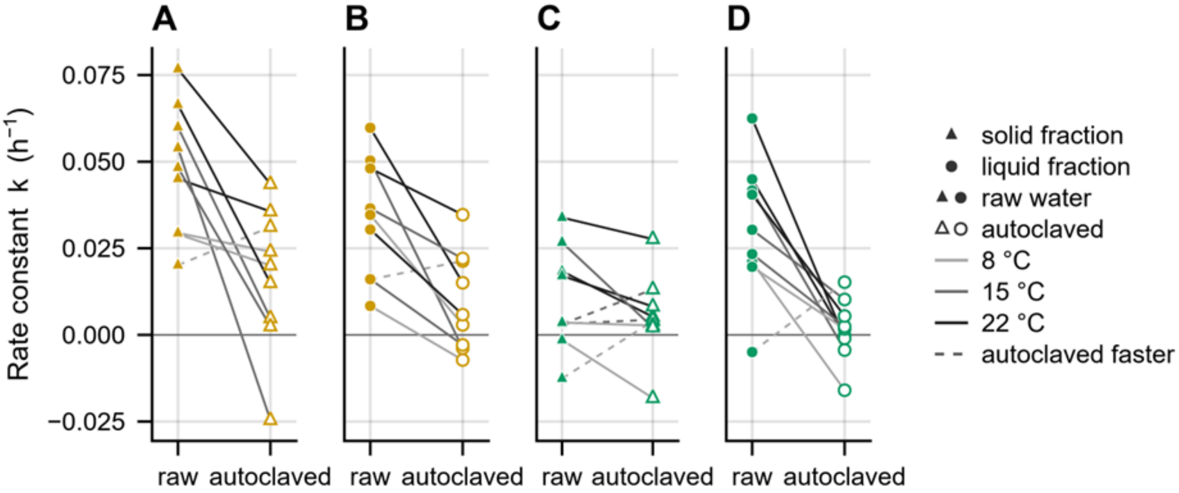


*Supplementary Figure S5. First-order ks in raw estuarine water and in the corresponding autoclaved control, for E11 (A, B) and CVB5 (C, D) in the solid (A, C) and liquid (B, D) fractions. Color denotes EV type (E11 yellow, CVB5 green). The horizontal rule is $k = 0$. Pooled over the 36 pairs by random-effects meta-analysis, the raw-minus-autoclaved difference in $k$ was $+0.0216\ h^{-1}$ (SE 0.0038).*

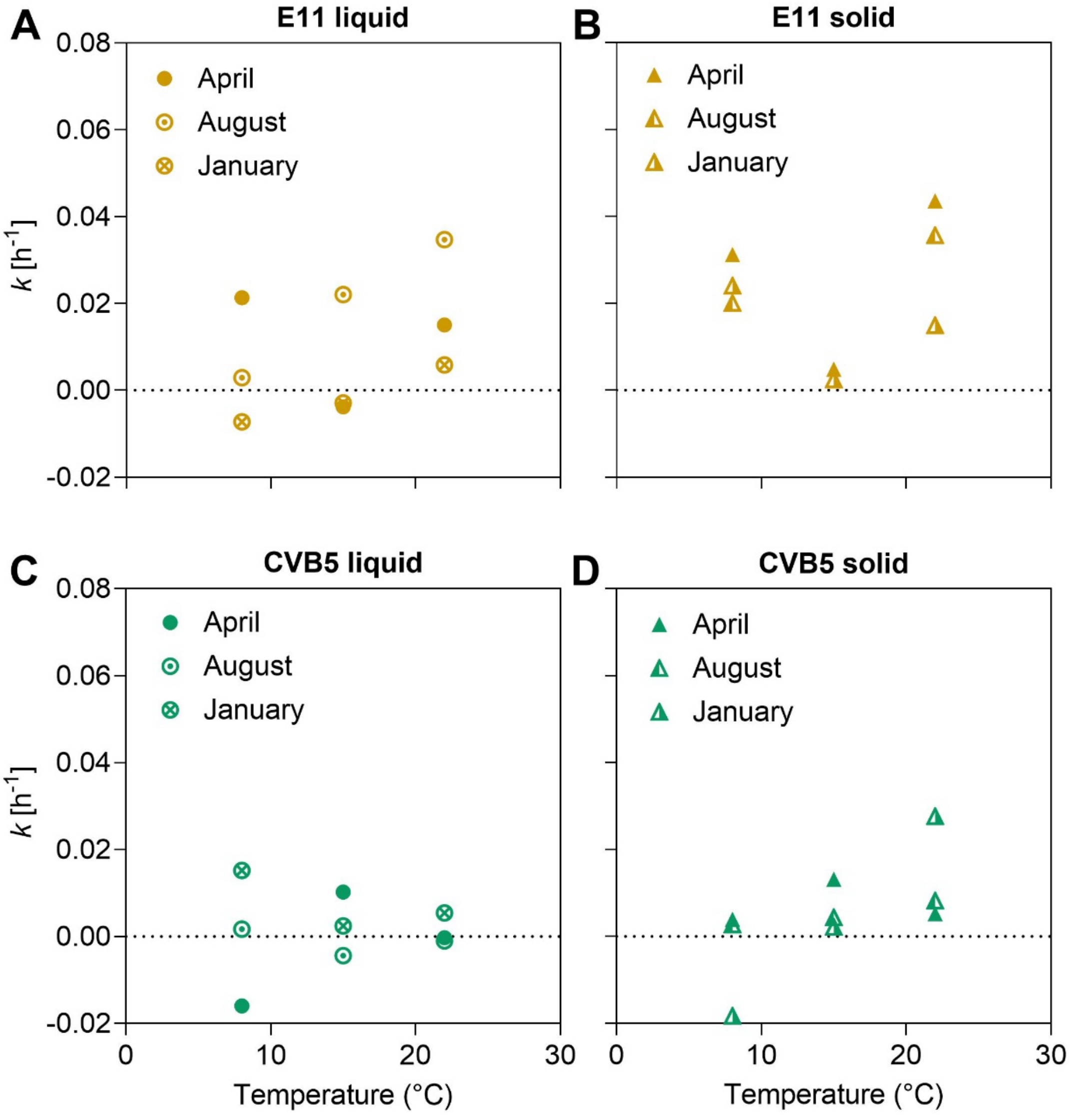



*Supplementary Figure S6. First-order abiotic ks plotted by temperature for E11 (A, B) and CVB5 (C, D) in the three different autoclaved estuarine water samples.*

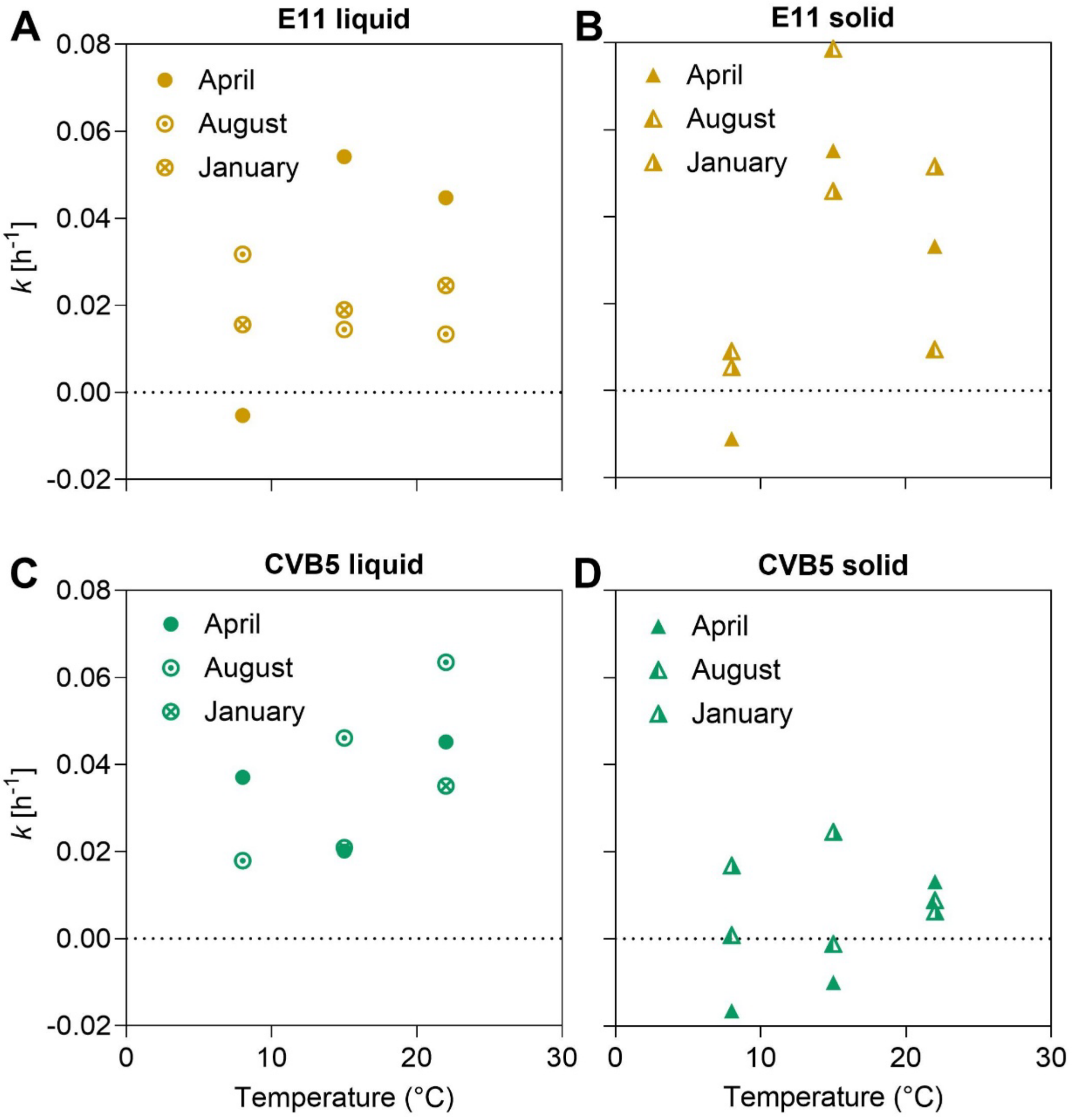


*Supplementary Figure S7. First-order microbial ks plotted by temperature for E11 (A, B) and CVB5 (C, D), calculated as described in Equation 3.*

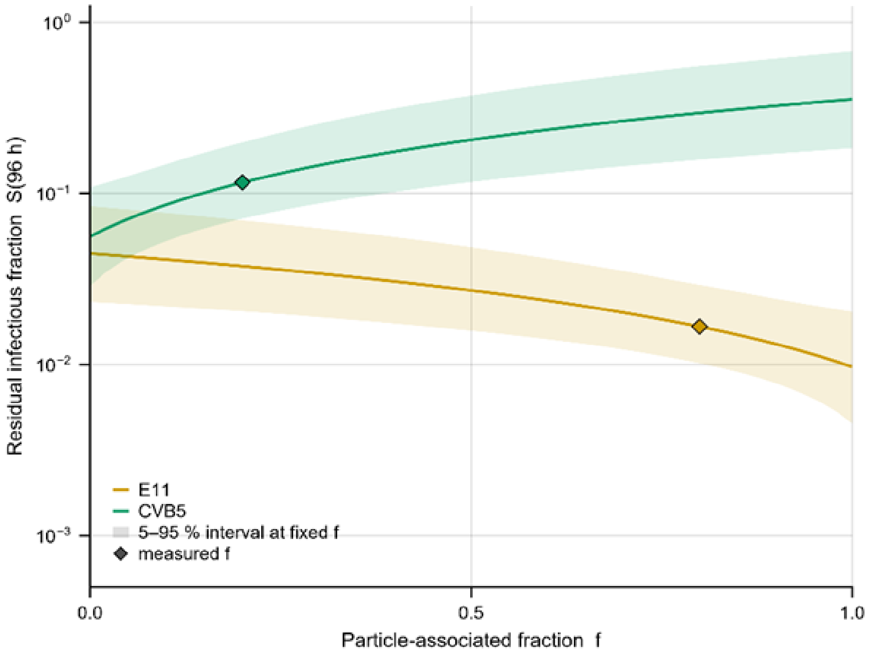


*Supplementary Figure S8. Residual infectious fraction at 96 h, S(96 h), as a function of the particle-associated fraction f, for E11 (yellow) and CVB5 (green) at 15°C. Curves are the two-fraction model (Equation 5) evaluated with f held at each value of the sweep. Shaded bands represent 5 to 95% Monte-Carlo intervals over the decay-parameter covariance at that fixed f, so the width of a band is parameter uncertainty and the spread along a curve is the sensitivity to f. Diamonds mark the values of f used in the main text, 0.8 for E11 and 0.2 for CVB5.*
